# A Dual-Axis Biomarker Framework Using Serum Leucine-rich Alpha-2 Glycoprotein and Prohaptoglobin for Treatment Stratification in Inflammatory Bowel Disease

**DOI:** 10.64898/2026.12.16.26363086

**Authors:** Takeo Yoshihara, Daisuke Sakon, Nobuhiko Asakura, Takahiro Amano, Shinichiro Shinzaki, Miyu Takahashi, Yutaro Minoura, Hiroki Sawa, Miyoung Ogawa, Yuri Tsujii, Taku Tashiro, Yuriko Otake-Kasamoto, Yuko Sakakibara, Takuya Yamada, Satoshi Hiyama, Tsutomu Nishida, Yoko Murayama, The OGF study group, Ryotaro Uema, Yoshiki Tsujii, Takahiro Inoue, Jumpei Kondo, Takayuki Ogino, Hideki Iijima, Yoshito Hayashi, Takahiro Kodama, Takashi Suzuki, Eiji Miyoshi, Tetsuo Takehara

**Affiliations:** Department of Gastroenterology and Hepatology, The University of Osaka, Graduate School of Medicine, Suita, Japan; Department of Molecular Biochemistry and Clinical Investigation, The University of Osaka, Graduate School of Medicine, Suita, Japan; Center for Mathematical Modeling and Data Science, The University of Osaka, Toyonaka, Japan; Department of Gastroenterology, Ikeda Municipal Hospital, Ikeda, Japan; Department of Gastroenterology, Hyogo Medical University School of Medicine, Nishinomiya, Japan; Department of Gastroenterology, National Hospital Organization Osaka National Hospital, Osaka, Japan; Department of Gastroenterology and Hepatology, Osaka Rosai Hospital, Sakai, Japan; Department of Gastroenterology, Japan Community Healthcare Organization Osaka Hospital, Osaka, Japan; Department of Gastroenterology, Toyonaka Municipal Hospital, Toyonaka, Japan; Department of Gastroenterology and Hepatology, Itami City Hospital, Itami, Japan; Department of Gastroenterological Surgery, The University of Osaka, Graduate School of Medicine, Suita, Japan; Department of Gastroenterology, Osaka International Medical & Science Center, Osaka Police Hospital, Osaka, Japan; Graduate School of Medical Safety Management, Jikei University of Health Care Sciences, Osaka, Japan; Department of Gastroenterology, Kansai Rosai Hospital, Amagasaki, Japan

**Author notes:** These authors equally contributed to this study. The OGF study group members: Satoshi Hiyama, Yasutaka Sasai, Yoshinori Doi, Satoshi Egawa, Toshio Yamaguchi, Mamoru Yura, Shinji Kitamura, Narihiro Shibukawa, Akira Takeda, Naruyasu Kakita, Shuko Iwatani, Shinjiro Yamaguchi, Takanori Inoue, Shinnosuke Kudo, Yoko Murayama, Shusaku Tsutsui, Koji Nagaike, Kengo Nagai, Hideharu Ogiyama, Hiromi Shimakoshi, Masahiko Tsujii, Shuji Ishii, Naoto Osugi, Tsutomu Nishida, Hiroyuki Ogawa, Shingo Tsuji, Yuko Sakakibara, Takayuki Yakushijin, Shoichiro Kawai, Manabu Araki, Takuya Yamada, Motohiro Hirao, Hiroyuki Fukui, Takashi Kizu, Masanori Nakahara, Takeo Yoshihara, Takahiro Amano, Shinichiro Shinzaki, Yutaro Minoura, Miyu Takahashi, Akiko Asakura, Hiroki Sawa, Miyoung Ogawa, Yuri Tsujii, Taku Tashiro, Yuriko Otake-Kasamoto, Ryotaro Uema, Yoshiki Tsujii, Takahiro Inoue, Hideki Iijima, Yoshito Hayashi and Tetsuo Takehara.

## Abstract

**Background:** Inflammatory bowel disease (IBD) is characterized by inflammatory heterogeneity, yet clinically applicable biomarkers that capture distinct aspects of inflammation and their associations with therapeutic responses remain limited.

**Methods:** Patients were enrolled from prospective multicenter IBD cohorts. Associations between serum leucine-rich alpha-2 glycoprotein (LRG), prohaptoglobin (proHp), endoscopic activity, and cytokine profiles were investigated. Epithelial experiments explored the regulation of proHp production. Disease-specific models integrating LRG and proHp were developed to estimate remission probabilities across therapeutic classes and evaluated through internal validation, temporal evaluation, and independent validation cohorts.

**Results:** LRG showed the strongest association with endoscopic activity in both ulcerative colitis (UC) and Crohn’s disease (CD). Principal component analysis showed distinct vector orientations for LRG and proHp, and LRG/proHp coordinates stratified cytokine profiles, with LRG associated predominantly with an IL-6/TNF-related pattern and proHp with an IL-8/IL-17A-related pattern. Mechanistic experiments showed that IL-22 induced epithelial proHp secretion through STAT3 signaling. In independent validation cohorts, remission rates were higher with model-matched than unmatched therapy in UC (81.5% vs 55.7%; OR 3.50, 95% CI 1.22–10.09; P=0.023) and CD (78.9% vs 53.7%; OR 3.24, 95% CI 1.20–8.76; P=0.020). In a temporally independent UC cohort, the model demonstrated moderate discrimination for clinical remission (AUC 0.734, 95% CI 0.566–0.902).

**Conclusion:** LRG and proHp provide complementary information on inflammatory biology in IBD, including an IL-22–STAT3-associated epithelial response. Their integration identifies biomarker-defined inflammatory states associated with therapeutic outcomes, supporting further evaluation of biologically informed treatment stratification.

## Introduction

Inflammatory bowel disease (IBD), comprising ulcerative colitis (UC) and Crohn’s disease (CD), is a chronic, immune-mediated disorder of the gastrointestinal tract affecting millions worldwide.^1, 2^ Over the past decade, therapeutic options have expanded rapidly with the introduction of multiple advanced therapies (AdT), including anti-tumor necrosis factor (TNF) agents, anti-integrin antibody, anti–interleukin (IL)-12/23 antibodies, anti–IL-23 antibodies, Janus kinase (JAK) inhibitors, and sphingosine-1-phosphate receptor modulators.^3, 4^ Because these therapies target distinct inflammatory pathways, prioritizing the most appropriate therapeutic class for an individual patient remains challenging. Consequently, many patients undergo sequential treatment changes before achieving disease control. Despite the expanding therapeutic repertoire, clinically applicable baseline biomarkers capable of informing therapeutic class selection remain limited. Accordingly, the development of practical biomarker-guided approaches to support individualized treatment decisions has become a major goal of precision medicine in IBD.^5–8^

Current biomarker-guided management of IBD is focused primarily on the assessment of inflammatory burden. Serum C-reactive protein (CRP) and fecal calprotectin (FCAL) are widely used in clinical practice and play a central role in treat-to-target strategies because of their association with endoscopic inflammation.^9–12^ CRP provides a serum-based measure of systemic inflammation, whereas FCAL offers greater intestinal specificity.^9, 10, 13^ Despite their different biological origins, both are used primarily to assess inflammatory burden and mucosal inflammation. Their principal role therefore remains the estimation of inflammatory activity rather than supporting therapeutic class selection based on the underlying biology of an individual patient’s disease.^14, 15^

Not all patients with comparable disease activity respond similarly to a given therapy, suggesting that inflammatory burden alone does not fully explain therapeutic responsiveness. Recent studies have highlighted the biological diversity of IBD and demonstrated that patients with similar clinical or endoscopic activity may exhibit distinct inflammatory programs.^7, 8, 14, 16^ Although transcriptomic, proteomic, and other multi-omic approaches have provided important insights into these differences, their complexity currently limits routine clinical application. Therefore, there remains a need for practical biomarkers that can be readily implemented in clinical practice while providing information beyond inflammatory burden alone to support biologically informed treatment stratification.

Leucine-rich alpha-2 glycoprotein (LRG) was introduced as a serum biomarker to address limitations of CRP in the assessment of intestinal inflammation.^17–22^ Unlike CRP, which is synthesized predominantly in the liver, LRG is induced by multiple inflammatory stimuli and can be produced by a variety of cell types, including immune and epithelial cells.^23^ Consequently, LRG has been shown to correlate closely with endoscopic disease activity and may detect inflammatory activity not fully captured by CRP.^17–19, 21, 24^ However, like CRP and FCAL, LRG has primarily been studied as a biomarker of inflammatory burden and disease activity. Independently, we previously identified serum prohaptoglobin (proHp), detected using the 10-7G monoclonal antibody, as a biomarker associated with intestinal inflammation in UC.^25^ We reported that proHp is produced within the intestinal mucosa. Notably, proHp showed little correlation with CRP in individuals without IBD, whereas a significant association emerged in patients with active intestinal inflammation. These observations suggested that proHp may provide information beyond the assessment of inflammatory burden alone.

We hypothesized that integrating biomarkers reflecting distinct biological dimensions of intestinal inflammation could capture inflammatory heterogeneity associated with therapeutic responsiveness in IBD. Therefore, we investigated the biological basis of LRG and proHp through cytokine profiling, transcriptomic analyses, and mechanistic experiments, and evaluated the association of a dual-biomarker framework with therapeutic responses across multiple complementary validation settings.

## Methods

### Study Design and Patient Cohorts

This study used prospective multicenter observational cohorts established through the Osaka Gut Forum (OGF), a collaborative network comprising the University of Osaka Hospital and affiliated institutions. Consecutive patients with UC or CD were enrolled at serum biomarker measurement, endoscopic assessment, or initiation of AdT. Therapeutic decisions were made independently by treating physicians as part of routine clinical practice.

Three analytic cohorts were defined: a Biomarker cohort with paired serum biomarker and endoscopic assessments; a Cytokine cohort with archived serum samples available for multiplex cytokine profiling; and an AdT cohort including patients initiating biologic or small-molecule therapy. Patients with acute severe UC requiring inpatient rescue therapy were excluded from treatment-stratification analyses.

For treatment modeling, patients enrolled in the AdT cohort between January 2019 and March 2024 were randomly divided into disease-stratified training and validation cohorts at a 1:1 ratio. A temporally independent UC cohort enrolled between April 2024 and March 2026 evaluated the prespecified model without updating. Clinical and endoscopic outcomes were assessed at Week 8. An independent prospective vedolizumab-treated UC cohort, with protocol-specified post-induction endoscopy at Week 14, was used for independent evaluation against objective endoscopic outcomes.

The clinical study was approved by the University of Osaka Hospital Ethical Review Board (No. 18209) and the institutional ethics committees of participating institutions, and all participants provided written informed consent. All animal experiments and procedures were approved by the Ethical Committee of the Animal Experiment Facility, School of Medicine, Division of Health Sciences, the University of Osaka (R05-3-02).

### Clinical Assessment and Biomarker Measurement

Clinical activity was assessed using the partial Mayo score (PMS) in UC and the Crohn’s Disease Activity Index (CDAI) in CD.^26, 27^ Clinical remission was defined as PMS ≤2 with no individual subscore >1 in UC and CDAI <150 in CD. Endoscopic severity was assessed using the Mayo Endoscopic Subscore (MES) and the Crohn’s Disease Endoscopic Index of Severity (CDEIS), respectively.^26, 28^ Mucosal healing was defined as MES ≤1 in UC and CDEIS <4 in CD.

Serum LRG was measured using a latex turbidimetric immunoassay, CRP by immunoturbidimetry, and proHp using a sandwich enzyme-linked immunosorbent assay incorporating the monoclonal antibody 10-7G. ^25^

### Biomarker, Cytokine, and Transcriptomic Analyses

Associations between serum biomarkers and endoscopic activity were evaluated using receiver operating characteristic (ROC) analyses and principal component analyses (PCA). Serum cytokine profiles were characterized using multiplex bead-based assays, PCA, principal component regression, hierarchical clustering, and generalized additive models.^29^ Public bulk transcriptomic (GSE193677) and single-cell RNA-sequencing (GSE231993) datasets were analyzed to investigate the biological basis of the LRG–proHp axis.^30, 31^ Mechanistic validation included western blotting, in situ hybridization, experimental colitis, cytokine stimulation of epithelial and hematopoietic cells, STAT3 inhibition, and human colonic organoid experiments. Detailed procedures are provided in the Supplementary Methods.

### Development and Validation of the Treatment-Stratification Model

Disease-specific logistic regression models incorporating biomarker levels, therapeutic class, and prespecified biomarker–treatment interaction terms were developed using the training cohort. Patients were classified as matched when the administered therapeutic class corresponded to the model-prioritized class and as unmatched otherwise.

Candidate biomarker models were compared across 30 independent random train–validation splits. Robustness was further assessed by 5-fold and leave-one-out cross-validation.^32, 33^ Temporal validation was performed by applying the prespecified UC model without updating to the temporally independent cohort. Independent evaluation in the vedolizumab-treated UC cohort examined associations between model predictions and objective endoscopic and clinical outcomes. Detailed modeling procedures and validation methods are provided in the Supplementary Methods.

### Statistical Analysis

Analyses were performed using R version 4.4.2. Continuous and categorical variables were compared using nonparametric and categorical tests, respectively, and correlations using Spearman’s rank correlation. Logistic regression was used for binary outcomes, with odds ratios and 95% confidence intervals reported where applicable. ROC curves were compared using DeLong’s method.^34^ Multiple testing was controlled using the Benjamini–Hochberg procedure. All tests were two-sided with P<0.05 considered significant. Detailed statistical procedures are provided in the Supplementary Methods.

## Results

### Study cohorts

The OGF, a collaborative network comprising the University of Osaka and 20 affiliated institutions, maintains a prospective observational cohort of patients with IBD. For the present study, we analyzed three subcohorts derived from this database: a Biomarker cohort, in which serum biomarkers were measured at the time of endoscopic assessment; a Cytokine cohort, in which circulating cytokines were quantified; and an AdT cohort, in which serum samples were obtained before initiation of biologic or small-molecule therapy (Supplementary Figure 1).

The baseline characteristics of the Biomarker, Cytokine, and AdT cohorts are summarized in Table 1. For treatment-response modeling, the AdT cohort was randomly divided into training and independent validation cohorts in a 1:1 ratio. Baseline characteristics of the training and validation cohorts are presented in Table 2. The distributions of therapeutic classes and individual agents within the training and validation cohorts are provided in Supplementary Tables 1 and 2 for UC and CD, respectively.

**Table 1.**
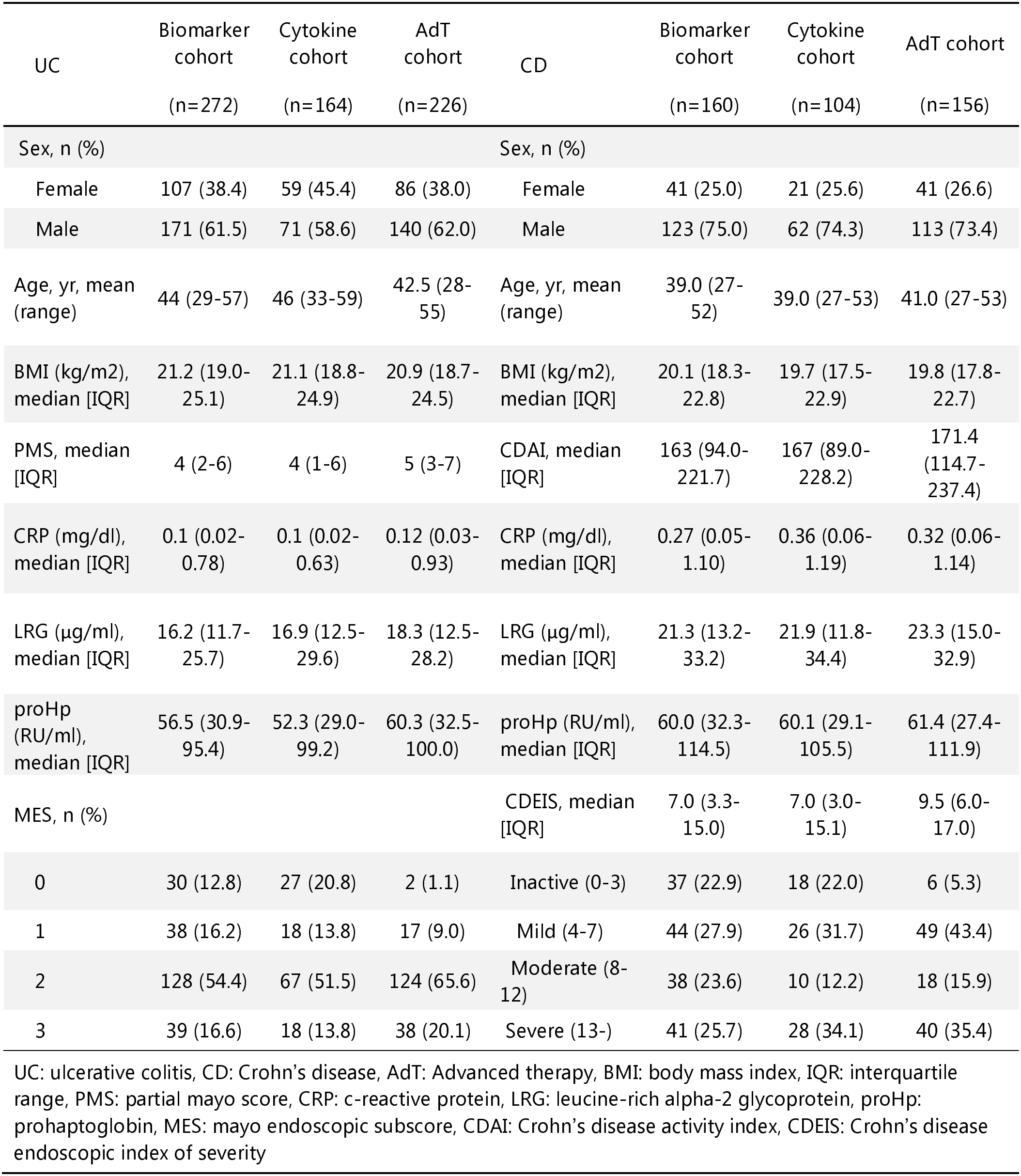
Patient characteristics.

**Table 2.** Patient characteristics of the training cohort and validation cohort.

| UC | Training (n=111) | Validation (n=115) | P-Value | CD | Training (n=77) | Validation (n=79) | P-Value |
|---|---|---|---|---|---|---|---|
| Male, n (%) | 66 (59.5) | 74 (64.3) | n.s. | Male | 51 (66.2) | 63 (79.7) | n.s. |
| Age, yr, mean (range) | 44 (27-54) | 42 (29-57) | n.s. | Age, yr, mean (range) | 42 (27-54) | 38 (26-52) | n.s. |
| BMI (kg/m2), median [IQR] | 21.9 (18.7-24.6) | 20.1 (18.6-23.2) | n.s. | BMI (kg/m2), median [IQR] | 19.9 (17.8-23.5) | 19.1 (17.8-22.0) | n.s. |
| Disease duration yr, median [IQR] | 6 (1–16) | 5 (1.5–14.5) | n.s. | Disease duration yr, median [IQR] | 8 (0–24.5) | 12 (0–26.0) | n.s. |
| Disease phenotype (E1/E2/E3), % | 4/23/73 | 2/26/72 | n.s. | Disease phenotype (L1/L2/L3), % | 24/20/56 | 24/7/68 | n.s. |
|  |  |  |  | Disease phenotype (B1/B2/B3), % | 38/48/14 | 37/41/22 | n.s. |
|  |  |  |  | Perianal disease, n (%) | 52 (45) | 15 (37) | n.s. |
| Concomitant medication |  |  |  | Concomitant medication |  |  |  |
| Steroids, n (%) | 79 (47) | 36 (61) | n.s. | Steroids, n (%) | 33 (29) | 12 (30) | n.s. |
| Thiopurine, n (%) | 50 (30) | 16 (27) | n.s. | Thiopurine, n (%) | 29 (25) | 13 (32) | n.s. |
| AdT history, n (%) |  |  | n.s. | AdT history, n (%) |  |  | n.s. |
| naïve | 118 (71) | 47 (80) |  | naïve | 66 (57) | 25 (63) |  |
| exposure | 49 (29) | 12 (20) |  | exposure | 48 (43) | 15 (37) |  |
| PMS, median [IQR] | 5 (3-7) | 6 (4-7) | n.s. | CDAI, median [IQR] | 171.4 (114.7-237.4) | 168.1 (91.6-231.2) | n.s. |
| CRP (mg/dl), median [IQR] | 0.12 (0.03-0.67) | 0.17 (0.04-3.11) | n.s. | CRP (mg/dl), median [IQR] | 0.32 (0.07-1.29) | 0.35 (0.06-0.94) | n.s. |
| LRG (µg/ml), median [IQR] | 17.1 (12.4-25.7) | 20.5 (13.2-35.2) | n.s. | LRG (µg/ml), median [IQR] | 23.0 (15.5-34.1) | 24.6 (14.7-28.9) | n.s. |
| proHp (RU/ml), median [IQR] | 59.8 (32.2-106.7) | 67 (34.4-95.0) | n.s. | proHp (RU/ml), median [IQR] | 60.9 (28.0-115.4) | 63.5 (26.4-104.0) | n.s. |
| MES, n (%) |  |  | n.s. | CDEIS, median [IQR], n (%) | 7.0 (3.3-15.0) | 7.0 (3.0-15.1) | n.s. |
| 0 | 0 (0) | 0 (0) |  | < 4 | 4 (4.9) | 2 (6.5) |  |
| 1 | 12 (8.7) | 7 (11.9) |  | 4-8 | 37 (45.1) | 12 (38.7) |  |
| 2 | 95 (68.8) | 29 (56.8) |  | 9-12 | 11 (13.4) | 7 (22.6) |  |
| 3 | 25 (18.1) | 13 (25.4) |  | > 12 | 30 (36.6) | 10 (32.3) |  |

UC: ulcerative colitis, CD: Crohn’s disease, BMI: body mass index, IQR: interquartile range, PMS: partial mayo score, CRP: c-reactive protein, LRG: leucine-rich alpha-2 glycoprotein, proHp: prohaptoglobin, MES: mayo endoscopic subscore, CDAI: Crohn’s disease activity index, CDEIS: Crohn’s disease endoscopic index of severity

### Correlation of serum biomarkers with endoscopic activity

Serum CRP, LRG, and proHp levels were compared across endoscopic severity categories in UC and CD (Figure 1a). In UC, all three biomarkers were significantly higher in patients with a MES of 3 than in those with MES 2, whereas no significant differences were observed between MES 0 and MES 1. In contrast, in CD, serum LRG and proHp differed significantly between patients with CDEIS scores of 4–8 and those with scores <4, whereas CRP did not. LRG showed the strongest correlation with continuous endoscopic activity in both UC (ρ = 0.551) and CD (ρ = 0.739), significantly exceeding CRP (UC, P = 0.019; CD, P < 0.001; Supplementary Figure 2).

**Figure 1.**
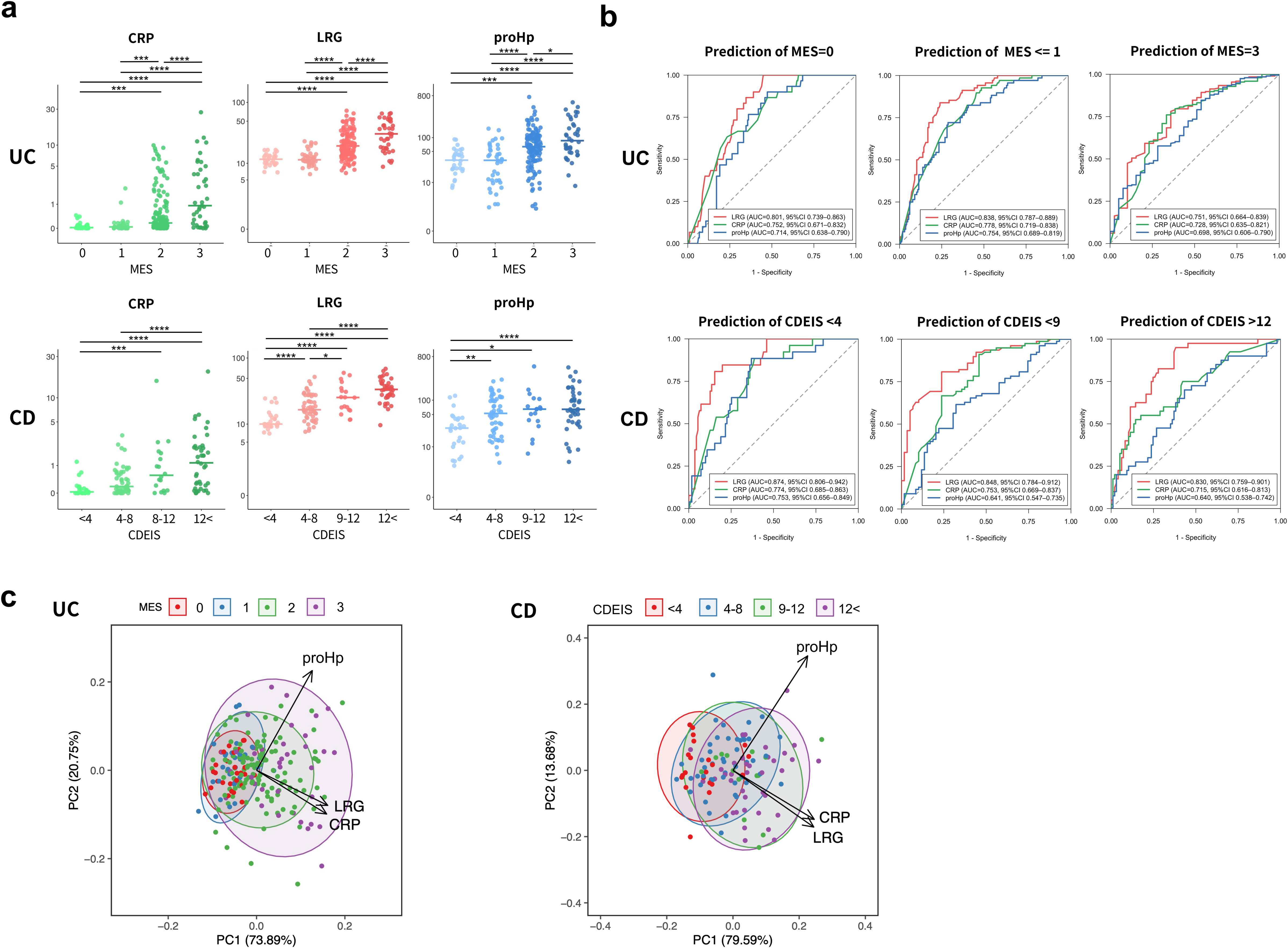
Serum biomarker profiles associated with endoscopic inflammatory severity in UC and CD. (a) Serum concentrations of CRP, LRG, and proHp according to endoscopic severity assessed by the Mayo Endoscopic Subscore (MES) in UC and the Crohn’s Disease Endoscopic Index of Severity (CDEIS) in CD. Data are shown as individual values and medians. (b) Receiver operating characteristic (ROC) analyses of CRP, LRG, and proHp for discrimination of endoscopic severity categories. UC: MES = 0, MES ≤ 1, and MES = 3. CD: CDEIS < 4, CDEIS < 9, and CDEIS > 12. Area under the curve (AUC) values and 95% confidence intervals are shown. (c) Principal component analysis (PCA) of CRP, LRG, and proHp in UC and CD. Statistical significance is indicated as follows: *P < 0.05; **P < 0.01; ***P < 0.001; ****P < 0.0001.

ROC analyses demonstrated that LRG consistently achieved the highest discriminative performance across clinically relevant endoscopic thresholds in both UC and CD (Figure 1b). In UC, AUCs for LRG were 0.801 for MES = 0, 0.838 for MES ≤1, and 0.751 for MES = 3. In CD, corresponding AUCs were 0.874 for CDEIS <4, 0.848 for CDEIS <9, and 0.830 for CDEIS >12.

Positive correlations were observed for all biomarker pairs. LRG and CRP showed the strongest correlation in both UC (r = 0.832) and CD (r = 0.807). In contrast, correlations between proHp and the other biomarkers were weaker, particularly in UC (Supplementary Figure 3). In addition, PCA demonstrated similar loading vectors for CRP and LRG, whereas proHp loaded orthogonally to both biomarkers (Figure 1c), suggesting that proHp captures biological information distinct from that reflected by CRP and LRG. Although LRG provided the highest discriminative performance as a single biomarker, only the addition of proHp, but not CRP, consistently resulted in the highest AUCs across the evaluated endoscopic thresholds (Supplementary Figure 4).

### Principal component and spatial analyses of cytokine patterns

In contrast to serum biomarkers, cytokine levels showed limited associations with endoscopic severity. Several cytokines (IFN-γ, IL-4, IL-13, and IL-22) were frequently below detection limits, and although IL-8 correlated with severity in UC and IL-6 in CD, no cytokine showed consistent associations across both diseases (Supplementary Figure 5). Notably, even the strongest cytokine correlations were weaker than those observed for LRG. These findings suggested that circulating cytokine networks could not be explained solely by inflammatory burden.

We therefore performed unsupervised clustering, PCA, and cytokine gradient mapping to characterize cytokine patterns across the LRG–proHp biomarker space (Figure 2). Hierarchical clustering identified two reproducible cytokine modules in both UC and CD: one comprising IL-5, IL-6, IL-10, and TNF-α, and another comprising IL-8 and IL-17A (Figure 2a,b). PCA confirmed this pattern, with the former contributing predominantly to PC1 and the latter to PC2 (Figure 2c,e). Principal component regression demonstrated that LRG was significantly associated with PC1, whereas proHp was unrelated to PC1 but strongly associated with PC2 (Figure 2d,f). These findings indicate that LRG and proHp reflect distinct cytokine-associated inflammatory programs, with LRG linked predominantly to IL-6/TNF-α–related responses and proHp associated with IL-8/IL-17A–related responses.

**Figure 2.**
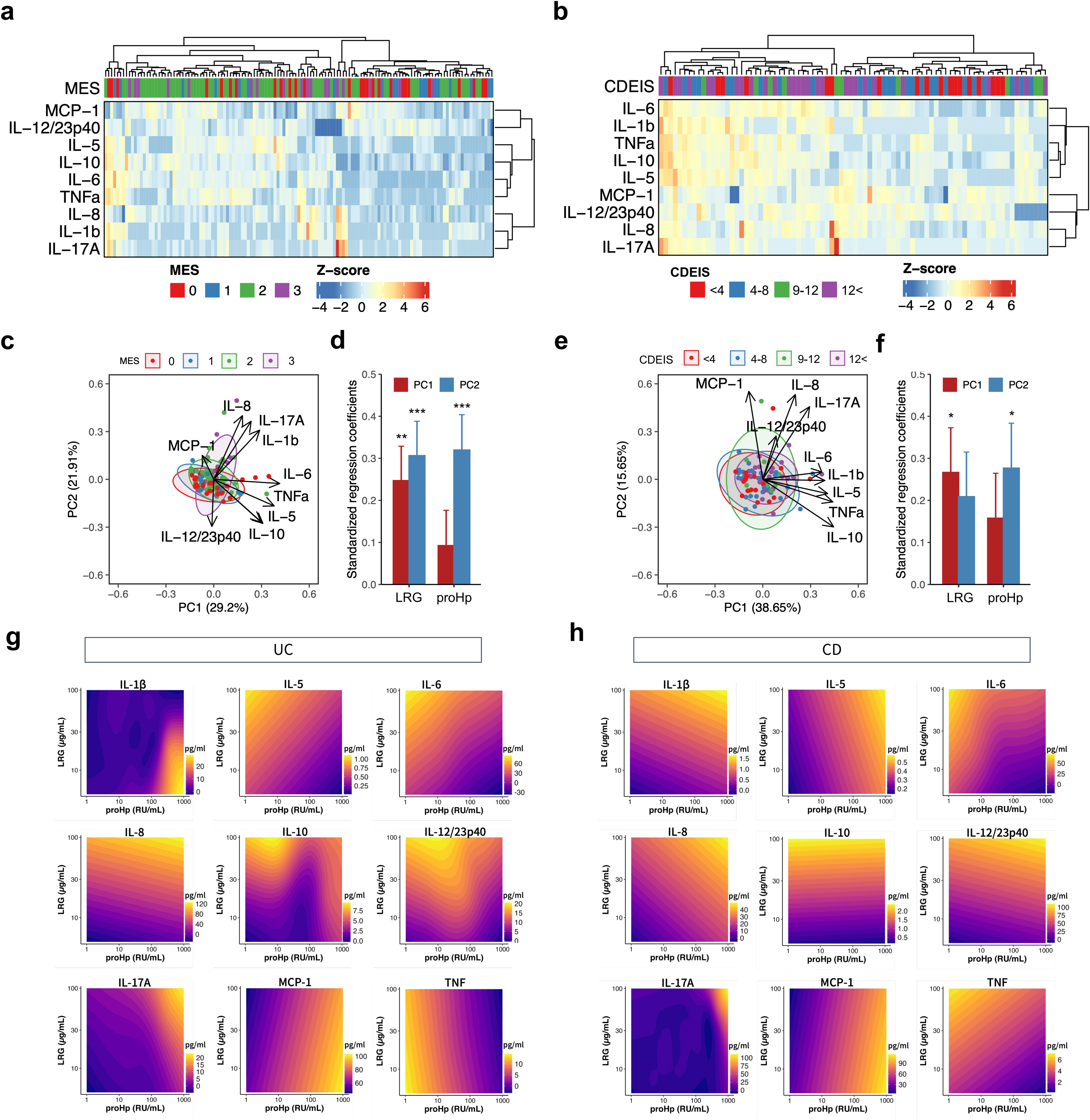
Principal component analysis and cytokine gradient mapping of serum cytokine profiles. (a, b) Unsupervised hierarchical clustering of serum cytokines in UC and CD. (c) Principal component analysis of serum cytokines in UC. (d) Principal component regression analyses linking cytokine principal components to serum biomarkers in UC. (e) Principal component analysis of serum cytokines in CD. (f) Principal component regression analyses linking cytokine principal components to serum biomarkers in CD. (g, h) Cytokine concentration gradient maps across the LRG–proHp coordinate space in UC and CD generated using generalized additive models. For principal component regression analyses, statistical significance is indicated as follows: *P < 0.05; **P < 0.01; ***P < 0.001.

Gradient mapping further demonstrated distinct cytokine distributions across the LRG–proHp plane (Figure 2g,h). IL-17A showed a common diagonal gradient across both UC and CD, indicating increasing levels along both the LRG and proHp axes. In UC, IL-8 exhibited a similar diagonal gradient, whereas in CD, IL-6 aligned predominantly with the LRG axis. MCP-1 (CCL2) showed a broadly similar proHp-associated gradient in both diseases, whereas IL-1β and TNF displayed disease-specific distributions. Pairwise comparisons of cytokine levels across biomarker-defined regions are shown in Supplementary Figure 6.

### Mechanistic validation: cell-specific production of LRG and proHp

We first examined the cellular source of proHp in intestinal inflammation. Western blot analysis detected proHp protein in intestinal tissue from patients with IBD (Figure 3a), and in situ hybridization demonstrated predominant localization of HP transcripts within intestinal epithelial cells, with little signal in infiltrating immune cells (Figure 3b). Hp expression was also markedly increased in intestinal epithelial cells isolated from dextran sulfate sodium-induced colitis mice, with only modest expression in mucosal lymphocytes and splenic CD11b cells (Supplementary Figure 7). These findings identify intestinal epithelial cells as an important source of proHp production during intestinal inflammation.

**Figure 3.**
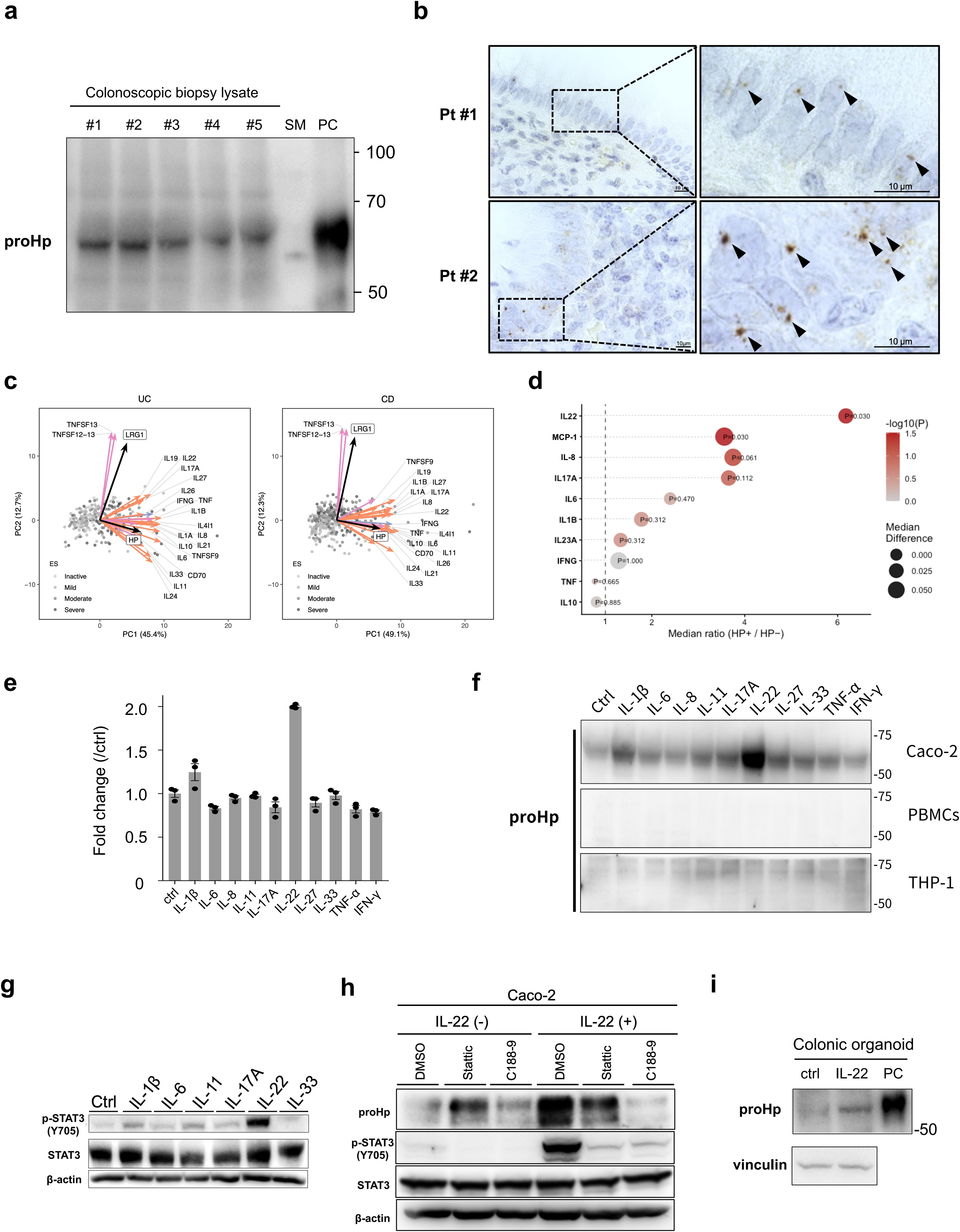
Mechanistic basis of epithelial proHp production and mucosal biomarker expression. (a) Detection of proHp protein in intestinal tissue by western blotting. (b) Localization of HP transcripts by in situ hybridization. (c) Principal component analysis of mucosal transcriptomic profiles derived from public UC and CD transcriptomic datasets. (d) Single-cell transcriptomic analysis of inflammatory cytokine expression burden according to epithelial HP detection in non-inflamed mucosa from a public UC dataset. Bubble size represents the median HP+/HP− expression ratio, and color intensity represents the median expression burden. (e) Fold changes in proHp production by Caco-2 cells following cytokine stimulation, as measured by 10-7G ELISA. (f) proHp secretion in Caco-2 cells, PBMCs, and THP-1 cells following cytokine stimulation. (g) STAT3 phosphorylation in Caco-2 cells after cytokine stimulation. (h) Effect of STAT3 inhibitors on IL-22-induced proHp secretion. (i) IL-22-induced proHp secretion in human colonic organoids.

Public transcriptomic analyses showed that both *HP* and *LRG1* were upregulated in IBD, although *HP* was preferentially increased in inflamed mucosa whereas *LRG1* was elevated in both inflamed and non-inflamed tissues (Supplementary Figure 8). Principal component analysis demonstrated distinct loading patterns for *HP* and *LRG1* in both UC and CD (Figure 3c), indicating different inflammatory transcriptional programs.

We next investigated the inflammatory microenvironment associated with epithelial *HP* expression using a public single-cell RNA-sequencing dataset of non-inflamed UC mucosa. Epithelial *HP* detection was associated with increased expression burdens of *IL22*, *CXCL8* (IL-8), and *CCL2* (MCP-1), with a similar trend for *IL17A*, whereas *IFNG, TNF, IL10*, and *IL23A* showed no clear association (Figure 3d).

To define the mechanism underlying epithelial proHp production, Caco-2 cells were stimulated with inflammatory cytokines. Only IL-22 induced proHp secretion, whereas IL-6, IL-1β, IL-17A, and other cytokines produced little or no response (Figure 3e,f). Peripheral blood mononuclear cells and THP-1 cells failed to produce detectable proHp following IL-22 stimulation (Figure 3f). IL-22 also induced robust STAT3 phosphorylation, and STAT3 inhibition with C188-9 or Stattic abolished IL-22-induced proHp secretion (Figure 3g,h). IL-22 similarly induced proHp secretion in human UC-derived colonic organoids (Figure 3i). Together, these findings identify IL-22–STAT3 signaling as a key pathway driving epithelial proHp production and provide a mechanistic basis for the distinct biological information captured by the proHp axis.

### Prediction of treatment response using a dual-biomarker logistic model

To compare the performance of the LRG+proHp framework with alternative biomarker configurations, we compared candidate models using treatment-matching benefit across repeated train–validation splits (Figure 4a). Treatment-matching benefit was defined as the difference in remission-induction rates between patients receiving model-matched therapy and those receiving unmatched therapy in the validation cohorts. Across repeated random splits, the LRG+proHp model showed the highest overall treatment-matching benefit among the evaluated biomarker configurations in both UC and CD.

**Figure 4.**
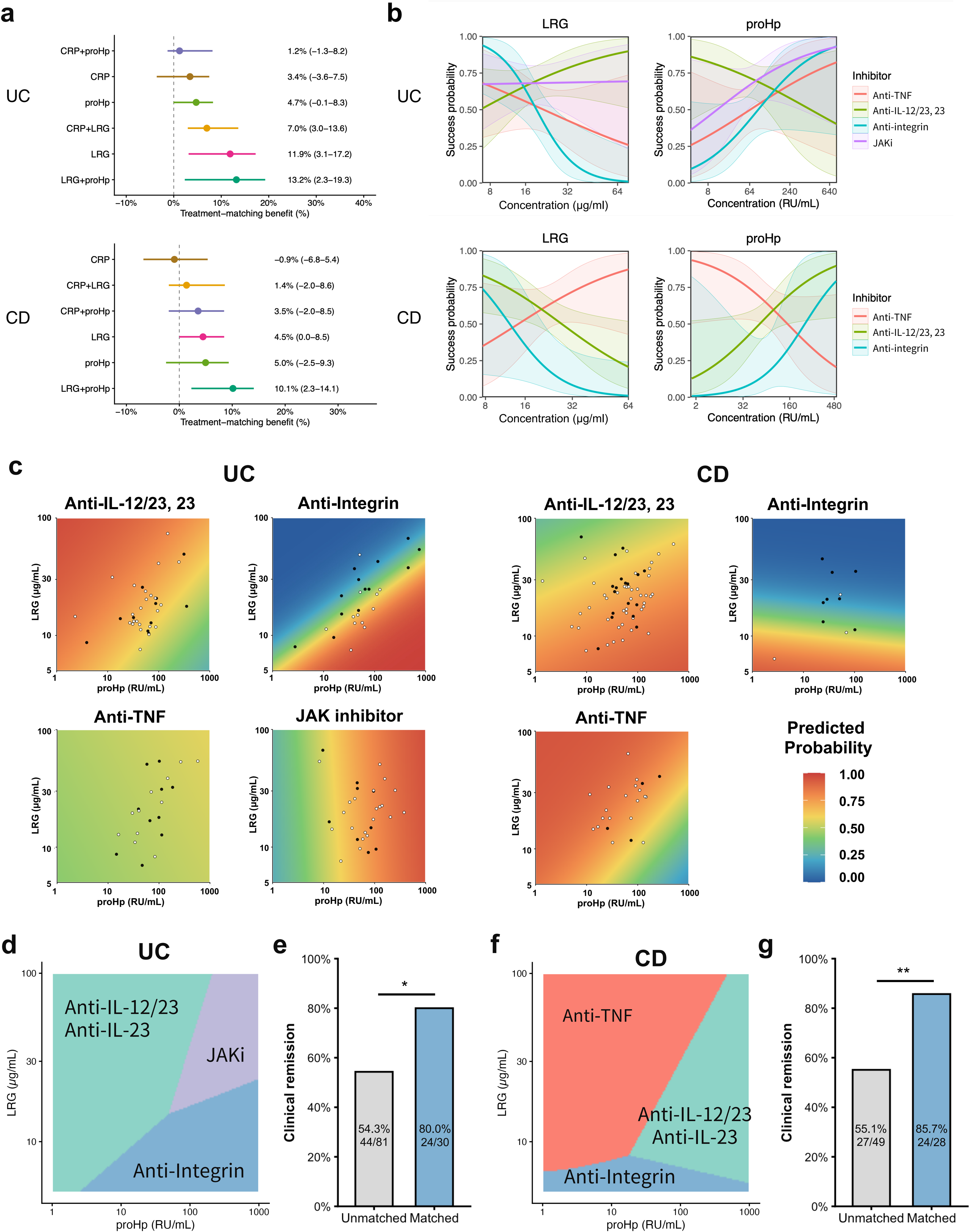
**Development of the LRG–proHp treatment stratification model**. (a) Comparison of candidate biomarker models based on treatment-matching benefit across repeated train–validation splits. (b) Marginal-effect analyses showing predicted remission probabilities according to LRG and proHp levels for each therapeutic class. (c) Drug class–specific response probability maps. (d, f) Integrated treatment maps assigning each coordinate to the therapeutic class with the highest predicted remission probability in UC and CD. (e, g) Remission-induction rates in matched and unmatched patients in the training cohorts.

A disease-specific logistic regression model incorporating LRG, proHp, therapeutic class, and predefined biomarker–treatment interaction terms was then constructed. Model selection identified final disease-specific models that retained LRG, proHp, and their interaction terms while excluding baseline clinical covariates such as age, sex, and prior treatment exposure (Supplementary Table 4). Standardized coefficients showed a significant negative main effect of LRG on remission, whereas several biomarker–treatment interaction terms showed positive effects (Supplementary Figure 9). Marginal-effect analyses further demonstrated distinct response-probability trajectories across the LRG and proHp axes according to therapeutic class (Figure 4b).

Drug class–specific response probabilities were visualized across the LRG–proHp coordinate space (Figure 4c). In UC, JAK inhibitors showed the highest predicted remission probabilities in the dual-high region, anti–IL-12/23 or IL-23 therapies in the LRG-high region, and anti-integrin therapy in the proHp-high region. In CD, anti-TNF therapy showed the highest model-predicted remission probabilities in LRG-dominant regions, whereas anti–IL-12/23 and anti-integrin therapies showed the highest predicted probabilities in proHp-dominant regions. These model-predicted response patterns were broadly aligned with the cytokine environments identified in Figure 2.

Drug-specific response surfaces were subsequently integrated into disease-specific treatment maps by assigning each LRG–proHp coordinate to the therapeutic class with the highest predicted probability of remission (Figure 4d,f). In the UC training cohort, model-matched patients achieved higher remission-induction rates than unmatched patients (80.0% vs. 54.3%; OR 3.36, 95% CI 1.24–9.10; P=0.016; Figure 4e). Similarly, in the CD training cohort, remission rates were 85.7% and 55.1%, respectively (OR 4.89, 95% CI 1.47–16.3; P=0.008; Figure 4g). Predicted treatment-success probabilities at representative coordinates are shown in Supplementary Figure 10, illustrating both the highest-ranked therapeutic class and the relative probabilities of alternative options.

### Validation and clinical relevance of the dual-biomarker framework

To evaluate generalizability, the prespecified model was applied without modification to the independent validation cohorts, and patients were projected onto the treatment maps according to their baseline LRG and proHp values (Figure 5a). Patients were classified as matched or unmatched according to whether the administered therapeutic class agreed with the model recommendation. Remission-induction rates were higher in matched than unmatched patients in both diseases (Figure 5b). In UC, remission was achieved in 81.5% of matched patients compared with 55.7% of unmatched patients (OR 3.50, 95% CI 1.22–10.09; P=0.023). In CD, corresponding remission rates were 78.9% and 53.7% (OR 3.24, 95% CI 1.20–8.76; P=0.020). Baseline characteristics were broadly comparable between matched and unmatched patients, except for sex distribution in the UC cohort (Supplementary Table 3). These findings support the reproducibility of associations between model-matched treatment and clinical remission in independent patient cohorts.

**Figure 5.**
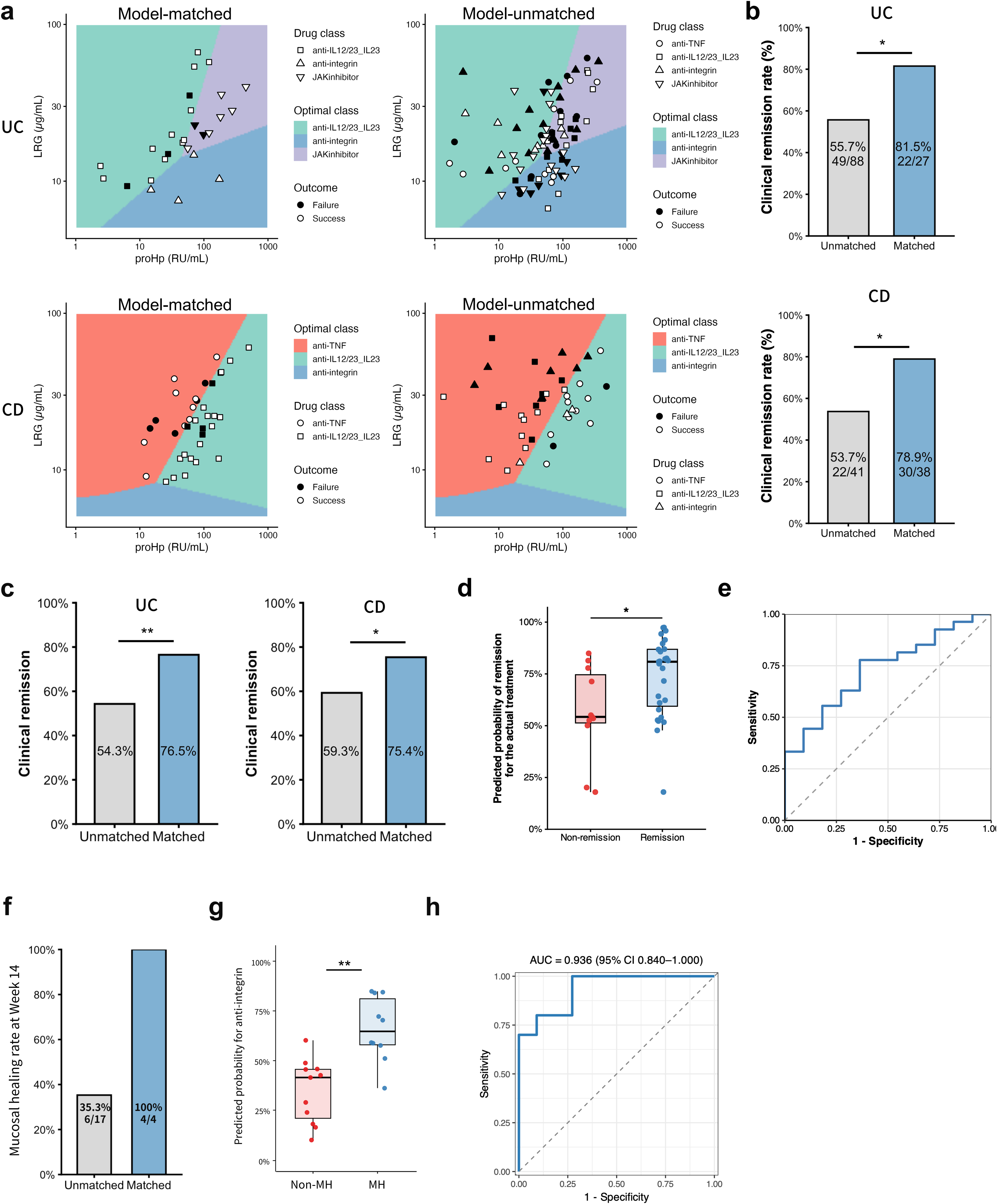
Multi-level validation of the dual-biomarker treatment-response framework. (a) Projection of patients from the independent validation cohorts onto the treatment maps. Symbols indicate administered therapeutic classes (circles, anti-TNF; squares, anti–IL-12/23 or IL-23; upward triangles, lymphocyte trafficking inhibitors; downward triangles, JAK inhibitors). White symbols indicate clinical remission and black symbols indicate treatment failure. (b) Clinical remission rates in matched and unmatched patients in the independent validation cohorts. (c) Five-fold cross-validation analyses. (d) Predicted probability of clinical remission for the administered therapeutic class according to clinical remission status in the temporal validation cohort. (e) Receiver operating characteristic (ROC) analysis of the model-predicted remission probability for the administered therapeutic class in the temporal validation cohort. (f) Mucosal healing according to model matching in an independent vedolizumab-treated UC cohort. (g) Model-predicted remission probabilities according to mucosal healing and clinical remission status in the independent vedolizumab-treated UC cohort. (h) Receiver operating characteristic (ROC) analysis of model-predicted remission probabilities for discrimination of mucosal healing in the independent vedolizumab-treated UC cohort. Statistical significance is indicated as follows: *P < 0.05; **P < 0.01.

To further assess model robustness, 5-fold cross-validation was performed using the combined training and validation cohorts. Model-matched patients consistently achieved higher remission rates than unmatched patients in both UC (76.5% vs. 54.3%; OR, 2.74; P = 0.0056) and CD (75.4% vs. 59.3%; OR, 2.10; P = 0.037) (Figure 5c). Similar findings were obtained using leave-one-out cross-validation (Supplementary Figure 11).

To evaluate the performance of the prespecified fixed treatment model in a temporally independent UC cohort, we applied the model without updating to patients enrolled during a later time period (Supplementary Table 1 and 5). Consistent with the validation cohorts, clinical remission was numerically more frequent in model-matched than unmatched patients (78.6% vs. 66.7%), although the difference did not reach statistical significance. The predicted probability of clinical remission for the therapeutic class actually administered was significantly higher in patients who achieved clinical remission than in non-remitters (median 0.809 [IQR, 0.594–0.869] vs. 0.542 [IQR, 0.513–0.746]; P = 0.026; Figure 5d). Each 10-percentage-point increase in the predicted probability was associated with higher odds of clinical remission (OR, 1.49; 95% CI, 1.05–2.27; P = 0.036). The model demonstrated moderate discrimination for clinical remission, with an area under the receiver operating characteristic curve of 0.734 (95% CI, 0.566–0.902; Figure 5e).

### Independent evaluation using objective endoscopic outcomes in a vedolizumab-treated UC cohort

To further evaluate the performance of the dual-biomarker treatment-prioritization framework against an objective endoscopic outcome, we analyzed an independent cohort of vedolizumab-treated UC patients (Supplementary table 1 and 6). Among patients who underwent assessment during induction, the proportion of mucosal healing was significantly higher in the model-matched group than in the unmatched group (100% vs. 35.3%, *P* = 0.035; Figure 5f).

We next examined whether the predicted probability for vedolizumab therapy was associated with treatment outcomes. Patients who achieved mucosal healing exhibited significantly higher predicted probabilities than those without healing (median 0.66 [IQR 0.59–0.82] vs. 0.43 [IQR 0.22–0.47], *P* = 0.0017; Figure 5g). Consistent with these findings, the predicted probability demonstrated excellent discrimination for mucosal healing, with an AUC of 0.936 (95% CI, 0.840–1.000; Figure 5h). Collectively, these findings demonstrate that model-derived probabilities were associated with objective endoscopic outcomes in a vedolizumab-treated cohort.

## Discussion

In this multicenter study, LRG and proHp provided complementary information on intestinal inflammation and revealed distinct inflammatory dimensions associated with therapeutic responsiveness in IBD. Cytokine profiling and mechanistic studies further supported that these biomarkers capture different inflammatory dimensions. When incorporated into disease-specific treatment-response models, the LRG–proHp framework identified regions associated with differential responsiveness to therapeutic classes. Associations between model-concordant treatment and higher remission rates were reproduced in validation and cross-validation analyses, with additional evidence from temporal evaluation in UC and an independent prospective UC cohort with endoscopic outcomes.

The distinction between LRG and proHp is central to the proposed framework. LRG showed the strongest association with endoscopic disease activity and was closely correlated with CRP, consistent with its role as a sensitive marker of inflammatory burden. In contrast, proHp was only weakly associated with CRP and LRG and occupied a distinct position in principal component analysis, indicating that it reflects biological processes not captured by conventional inflammatory biomarkers. Cytokine analyses further supported this distinction, with LRG associated predominantly with an IL-6/TNF-related inflammatory pattern and proHp with a cytokine profile enriched for IL-17A-, IL-8-, and CCL2-associated responses. Together, these findings indicate that LRG and proHp represent complementary rather than redundant inflammatory dimensions.

Mechanistic analyses further supported this interpretation. *HP* and *LRG1* showed distinct expression patterns in public mucosal transcriptomic data, and epithelial *HP* expression in single-cell data was associated with increased *IL22*, *CXCL8*, and *CCL2* expression. In vitro, IL-22 induced *HP* expression and proHp secretion in intestinal epithelial cells and human colonic organoids through STAT3 signaling, whereas IL-6 did not. These findings provide a mechanistic basis linking epithelial proHp production to IL-22–STAT3 signaling. The concordance of tissue localization, transcriptomic associations, epithelial cell experiments, STAT3 inhibition, and organoid findings further support an IL-22–STAT3-associated epithelial inflammatory program reflected by proHp, distinct from the IL-6-dominant inflammatory axis represented by LRG.^35, 36^

An additional conceptual feature of this study was the use of LRG and proHp as a two-dimensional coordinate system. Their near-orthogonal behavior in PCA provided a basis for projecting cytokine gradients and treatment-response surfaces onto the same space. This enabled biological heterogeneity and model-predicted remission probabilities across multiple therapeutic classes to be represented within a single framework rather than relying on individual biomarker thresholds. Treatment maps differed between UC and CD and broadly aligned with cytokine distributions across the LRG–proHp space, suggesting that this two-dimensional biomarker framework captures clinically relevant inflammatory heterogeneity.

The framework was evaluated using complementary validation strategies, including independent validation cohorts, repeated cross-validation, temporal validation, and the prospective endoscopy cohort. In the prespecified validation cohorts, patients receiving the model-prioritized therapeutic class had higher remission rates than those receiving another class, with similar findings in both 5-fold and leave-one-out cross-validation. The fixed UC model was subsequently applied without updating to a later-period cohort, where the predicted probability for the administered treatment was associated with remission. In the prospective endoscopy cohort, higher model-derived probabilities were associated with mucosal healing, which was more frequently achieved in model-matched patients. Collectively, these findings support associations between the dual-biomarker framework and therapeutic outcomes across different patient populations, analytical approaches, and time periods.

Recent perspectives on precision medicine in IBD have highlighted the lack of clinically applicable baseline biomarkers capable of informing therapeutic selection as a major unmet need.^5, 37^ The LRG–proHp framework complements current treat-to-target strategies by providing a biologically informed perspective on therapeutic response heterogeneity.^38^ Whereas established biomarkers are primarily used to assess disease activity and monitor treatment response, this framework links complementary inflammatory dimensions with therapeutic outcomes. By combining two readily measurable serum biomarkers that capture complementary biological information, the framework provides a basis for investigating inflammatory heterogeneity associated with therapeutic responsiveness without requiring complex molecular profiling. As therapeutic options continue to expand, practical serum biomarkers for biologically informed patient stratification are likely to become increasingly important.

Several limitations should be acknowledged. First, although serum samples and clinical data were collected within prospectively maintained cohorts, biomarker analyses and model development were performed retrospectively, and treatment allocation was determined by treating physicians rather than randomized. Consequently, residual confounding by indication cannot be excluded despite consistent findings across independent validation, repeated cross-validation, temporal evaluation, and the prospective endoscopy cohort. Second, all study populations were derived from a Japanese multicenter registry. Although additional temporal and independent evaluations supported the reproducibility of the framework, temporal validation was feasible only in UC, and the prospective endoscopy cohort included only patients treated with a single therapeutic class. Validation in geographically independent cohorts including multiple therapeutic classes will therefore be important. Third, the framework was designed to prioritize therapeutic classes rather than individual agents and was evaluated only for remission induction. Whether it can improve long-term treatment durability or other clinically relevant outcomes remains to be determined. Finally, broader clinical implementation of proHp will require assay standardization across laboratories. Prospective biomarker-guided interventional studies will ultimately be needed to determine the clinical utility of this framework.

In conclusion, LRG and proHp provide complementary information regarding intestinal inflammation in IBD. Integration of these biomarkers identified inflammatory heterogeneity associated with differential therapeutic responses across multiple therapeutic classes and showed consistent associations with clinical outcomes across complementary validation settings. These findings provide a biological foundation for further prospective evaluation of serum biomarker-guided treatment stratification in IBD.

## Contributors

Takeo Yoshihara led the conceptualization and the writing of the original draft. He also contributed to methodology, validation, formal analysis, investigation, resource acquisition and project administration. Daisuke Sakon led validation and investigation, and contributed to conceptualization, methodology, formal analysis, resource acquisition, and the original draft. Nobuhiko Asakura led methodology and formal analysis, and contributed to conceptualization, validation, investigation, resource acquisition, and the original draft. Takahiro Amano led resource acquisition and contributed to investigation and manuscript review and editing. Shinichiro Shinzaki contributed to resource acquisition, data curation, supervision, and manuscript review and editing. Miyu Takahashi, Yutaro Minoura, Hiroki Sawa, Miyoung Ogawa, Yuri Tsujii, Taku Tashiro, Yuriko Otake-Kasamoto, Yuko Sakakibara, Takuya Yamada, Satoshi Hiyama, Tsutomu Nishida, Yoko Murayama, The OGF study group, Takayuki Ogino, Hideki Iijima, and Eiji Miyoshi contributed to resource acquisition, data curation and manuscript review and editing. Yuriko Otake-Kasamoto and Takeo Yoshihara supported funding acquisition. Ryotaro Uema, Yoshiki Tsujii, Takahiro Inoue, Jumpei Kondo, Yoshito Hayashi and Takahiro Kodama contributed to data curation. Yoshito Hayashi and Takahiro Kodama also supported project administration. Takahiro Kodama, Takashi Suzuki and Tetsuo Takehara contributed to manuscript review and editing; Tetsuo Takehara led project administration. Eiji Miyoshi acquired funding. All authors contributed to manuscript review and editing. These authors equally contributed to this work: Takeo Yoshihara, Daisuke Sakon, Nobuhiko Asakura. Correspondence should be addressed to: Eiji Miyoshi or Tetsuo Takehara.

## Data sharing statement

The data supporting the findings of this study are available from the corresponding author upon reasonable request. Data sharing is subject to review and approval by the Institutional Review Boards of all participating institutions.

## Declaration of generative AI and AI-assisted technologies in the manuscript preparation process

During the preparation of this manuscript, the authors used ChatGPT (OpenAI) for language editing and to assist in refining R code used for selected figure preparation. All AI-assisted outputs were critically reviewed and verified by the authors, who take full responsibility for the accuracy and integrity of the final manuscript.

## Data Availability

All data produced in the present study are available upon reasonable request to the authors

## Acknowledgements

The authors thank all patients who participated in this study and the investigators and staff of the Osaka Gut Forum (OGF) collaborative network for their contributions to patient recruitment, clinical data collection, and sample collection.

## Supplementary figure legends

**Supplementary Figure 1.**
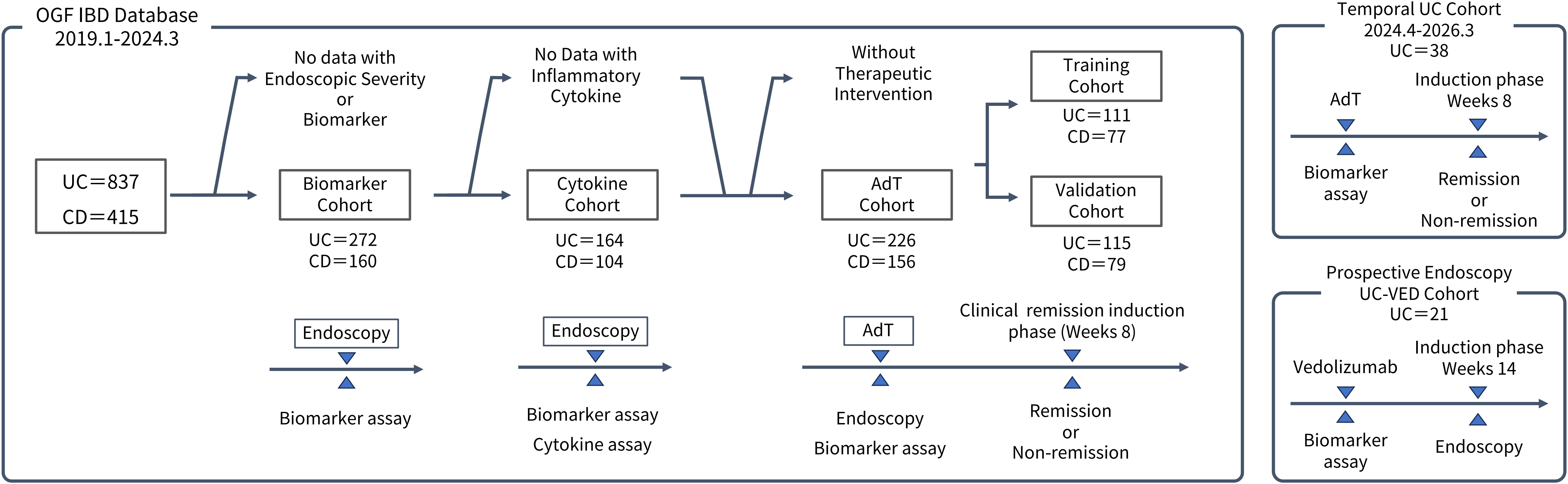
Study flowchart. Study flowchart showing construction of the Biomarker, Cytokine, and AdT cohorts from the OGF-IBD database. Patients with available serum biomarker measurements and endoscopic evaluation were included in the Biomarker cohort. Patients with stored serum samples suitable for multiplex cytokine analysis were included in the Cytokine cohort. Patients initiating advanced therapy were included in the AdT cohort, which was randomly divided into training and validation cohorts at a 1:1 ratio.

**Supplementary Figure 2.**
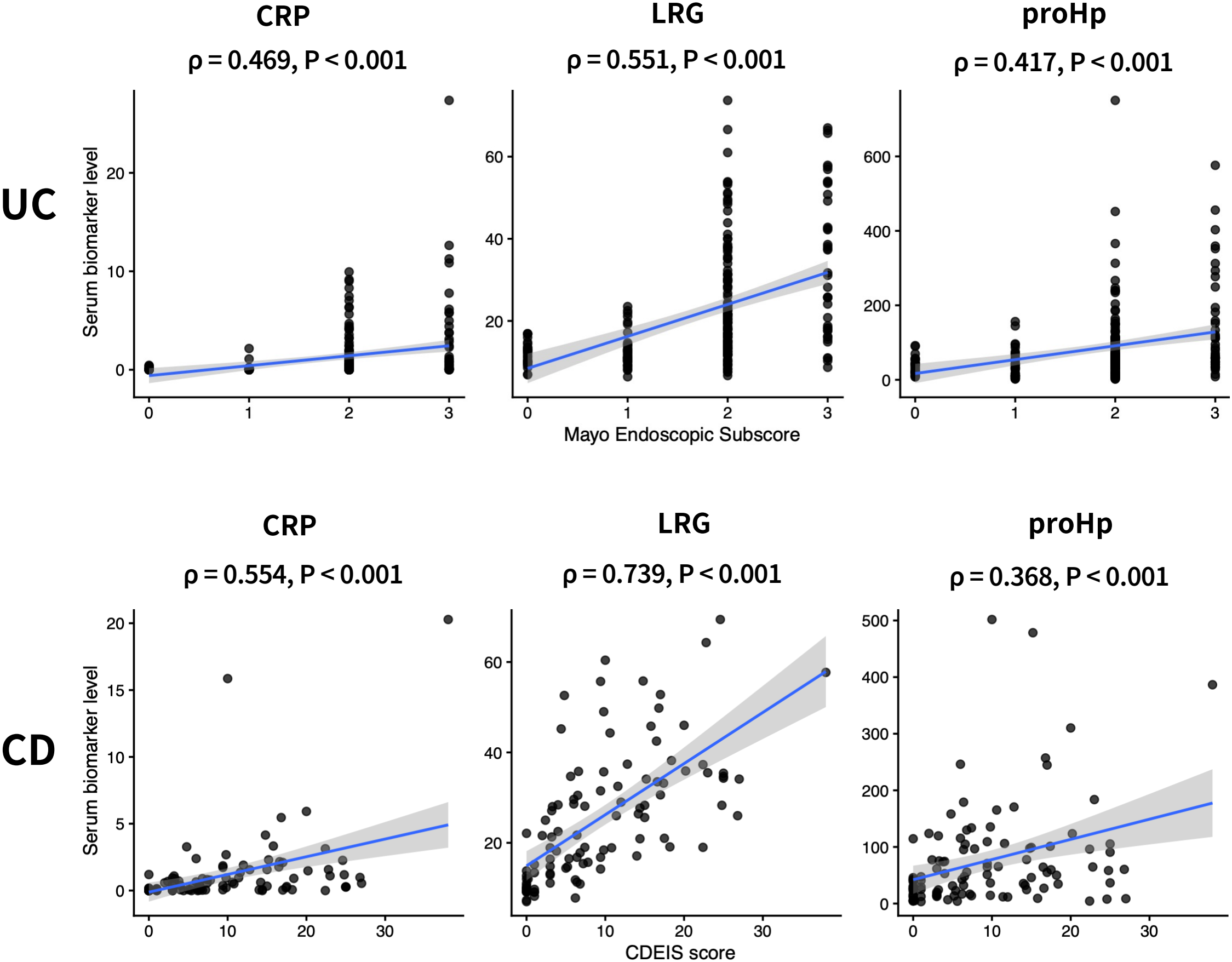
Correlation analyses of serum biomarkers and endoscopic disease activity. Scatter plots showing correlations between serum CRP, LRG, and proHp concentrations and endoscopic disease activity assessed by the Mayo Endoscopic Subscore (MES) in UC and the Crohn’s Disease Endoscopic Index of Severity (CDEIS) in CD. Correlation coefficients were calculated using Spearman’s rank correlation analysis.

**Supplementary Figure 3.**
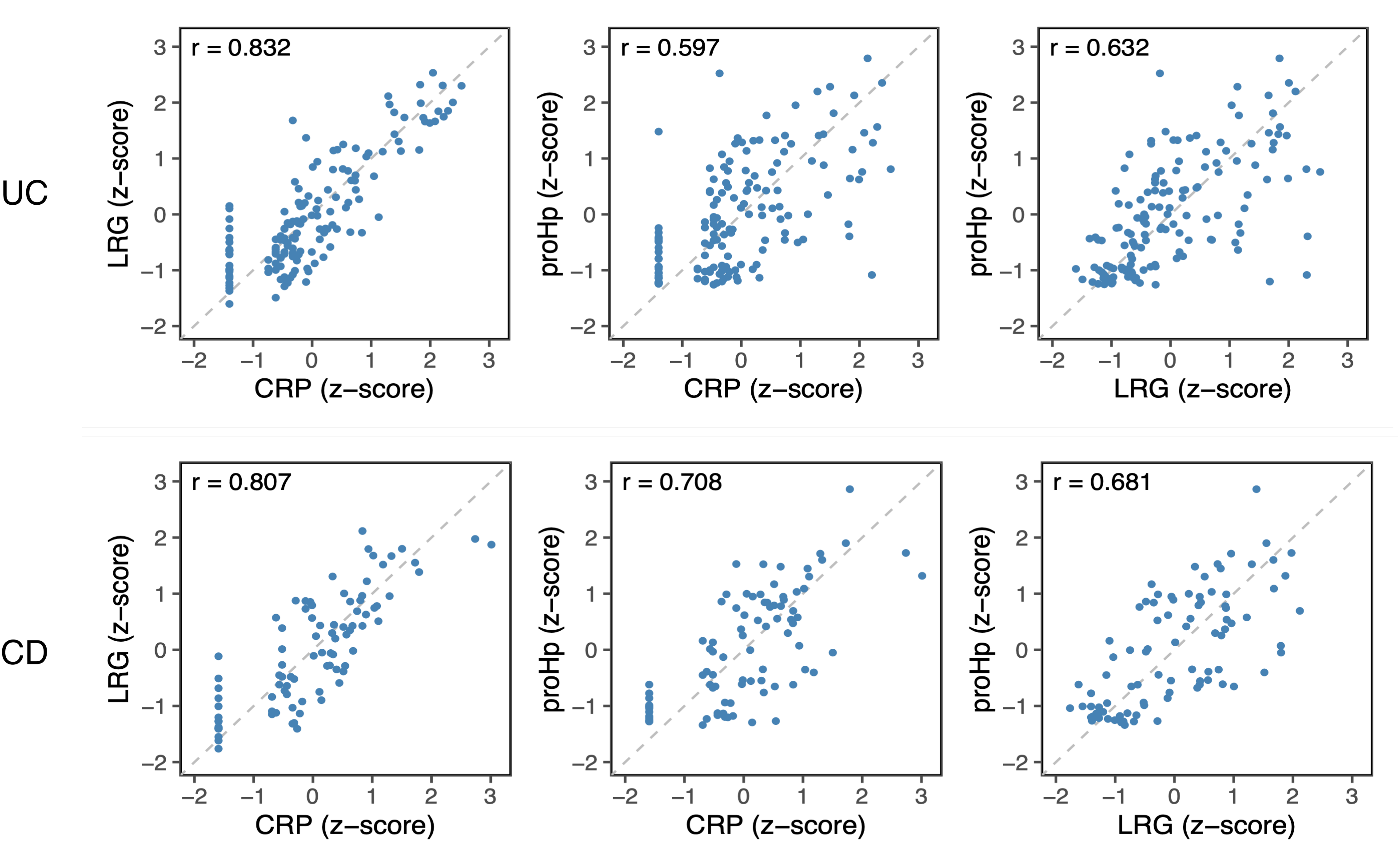
Correlations among CRP, LRG, and proHp in UC and CD. Pairwise correlations among CRP, LRG, and proHp displayed as z-scores. Pearson correlation coefficients are shown to illustrate the strength and direction of associations among the serum biomarkers.

**Supplementary Figure 4.**
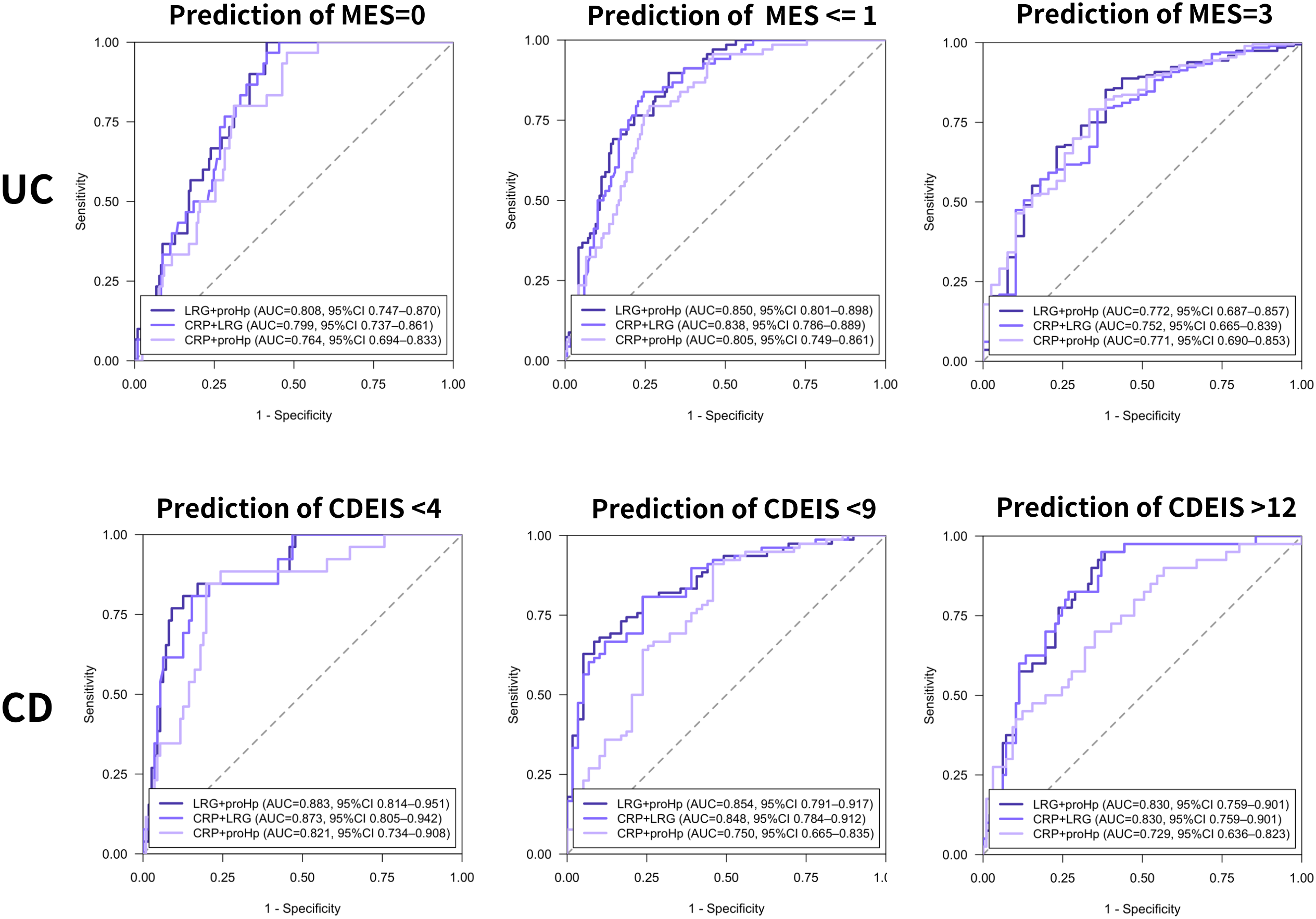
ROC analyses of biomarker combinations for prediction of endoscopic remission. Receiver operating characteristic (ROC) analyses comparing the predictive performance of individual biomarkers and biomarker combinations for endoscopic remission in UC (upper panels) and CD (lower panels). Models included CRP, LRG, proHp, CRP+LRG, CRP+proHp, and LRG+proHp. Area under the curve (AUC) values and 95% confidence intervals are shown.

**Supplementary Figure 5.**
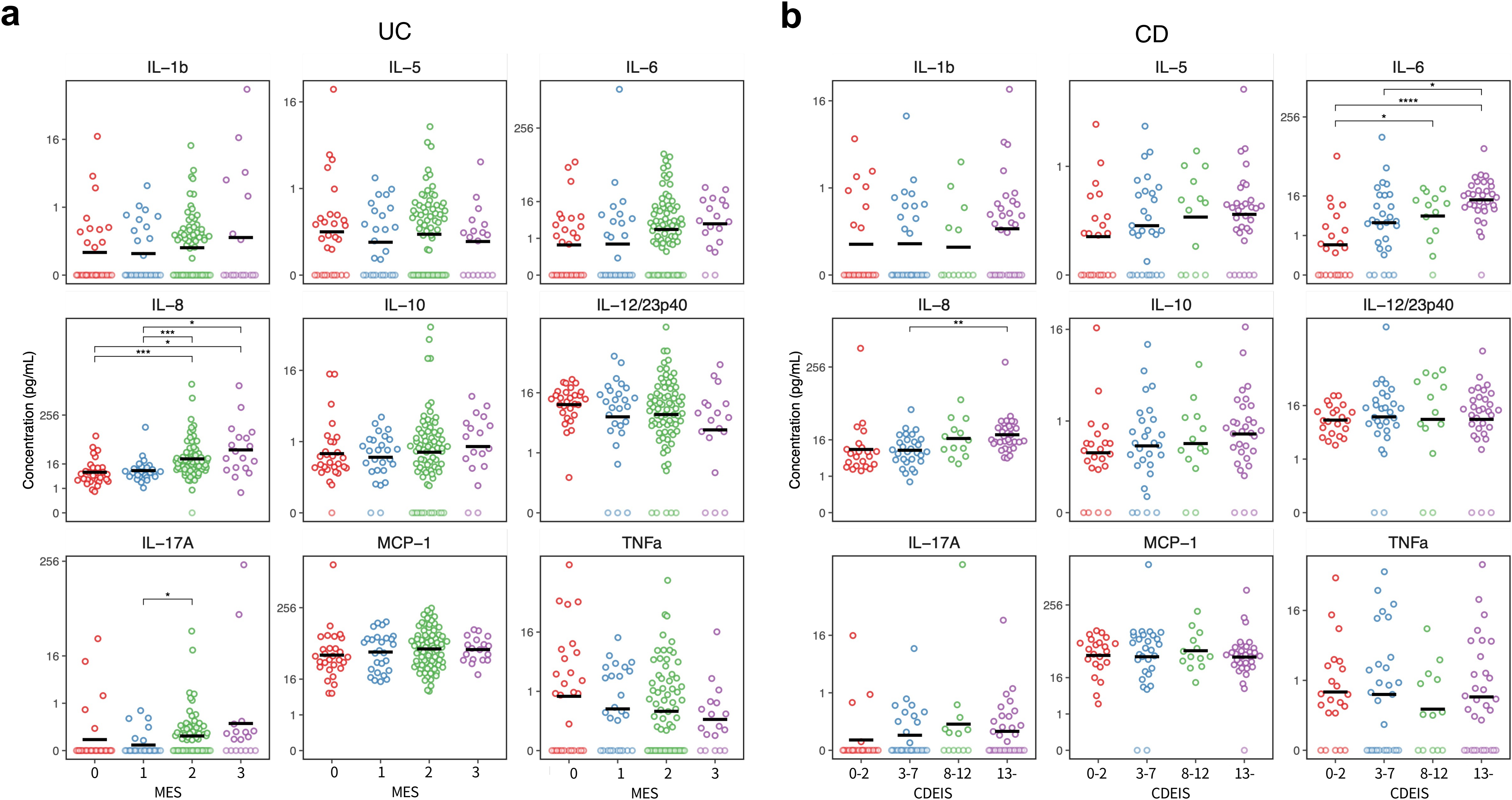
Serum cytokine concentrations according to endoscopic severity. Serum concentrations of IL-1β, IL-5, IL-6, IL-8, IL-10, IL-12/23p40, IL-17A, MCP-1, and TNF according to endoscopic severity assessed by MES in UC and CDEIS in CD. Statistical significance is indicated as follows: *P < 0.05; **P < 0.01; ***P < 0.001; ****P < 0.0001.

**Supplementary Figure 6.**
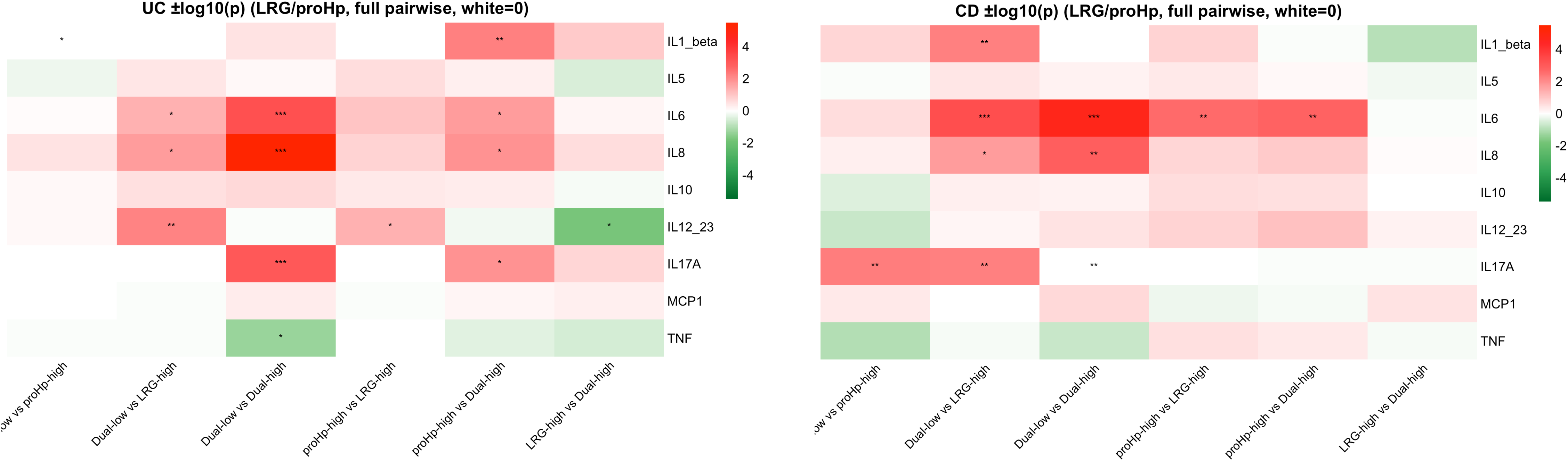
Serum cytokine concentrations across biomarker-defined regions. Serum cytokine concentrations were compared across four biomarker-defined regions based on median serum LRG and proHp levels (Dual-low, LRG-high, proHp-high, and Dual-high) in UC and CD. Cytokines analyzed included IL-1β, IL-5, IL-6, IL-8, IL-10, IL-12/23p40, IL-17A, MCP-1, and TNF. Significant differences between groups are indicated.

**Supplementary Figure 7.**
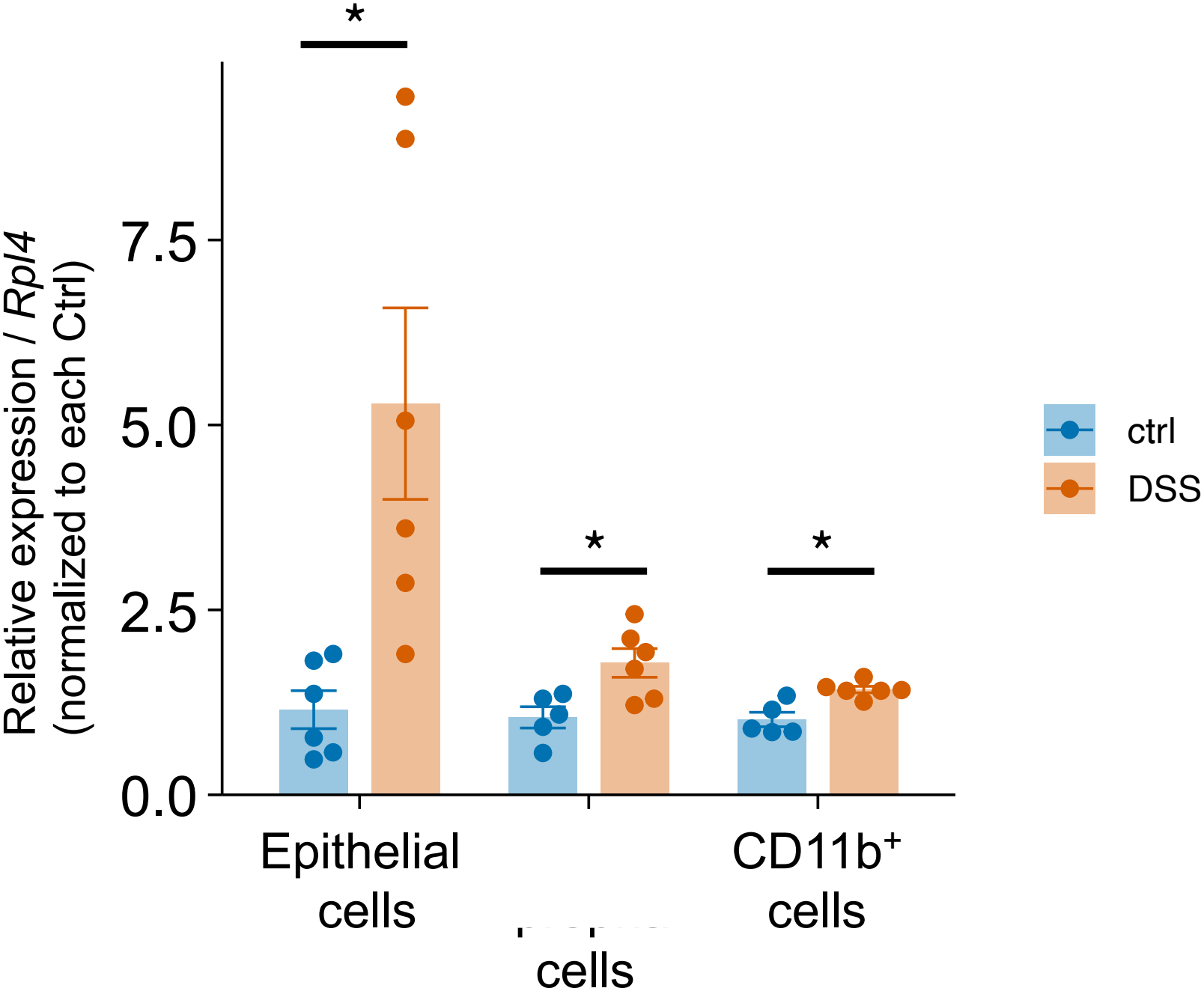
HP expression in DSS colitis mice. HP expression in intestinal epithelial cells, lamina propria cells, and splenic CD11b^+^ cells isolated from DSS-induced colitis mice. Statistical significance is indicated as follows: *P < 0.05.

**Supplementary Figure 8.**
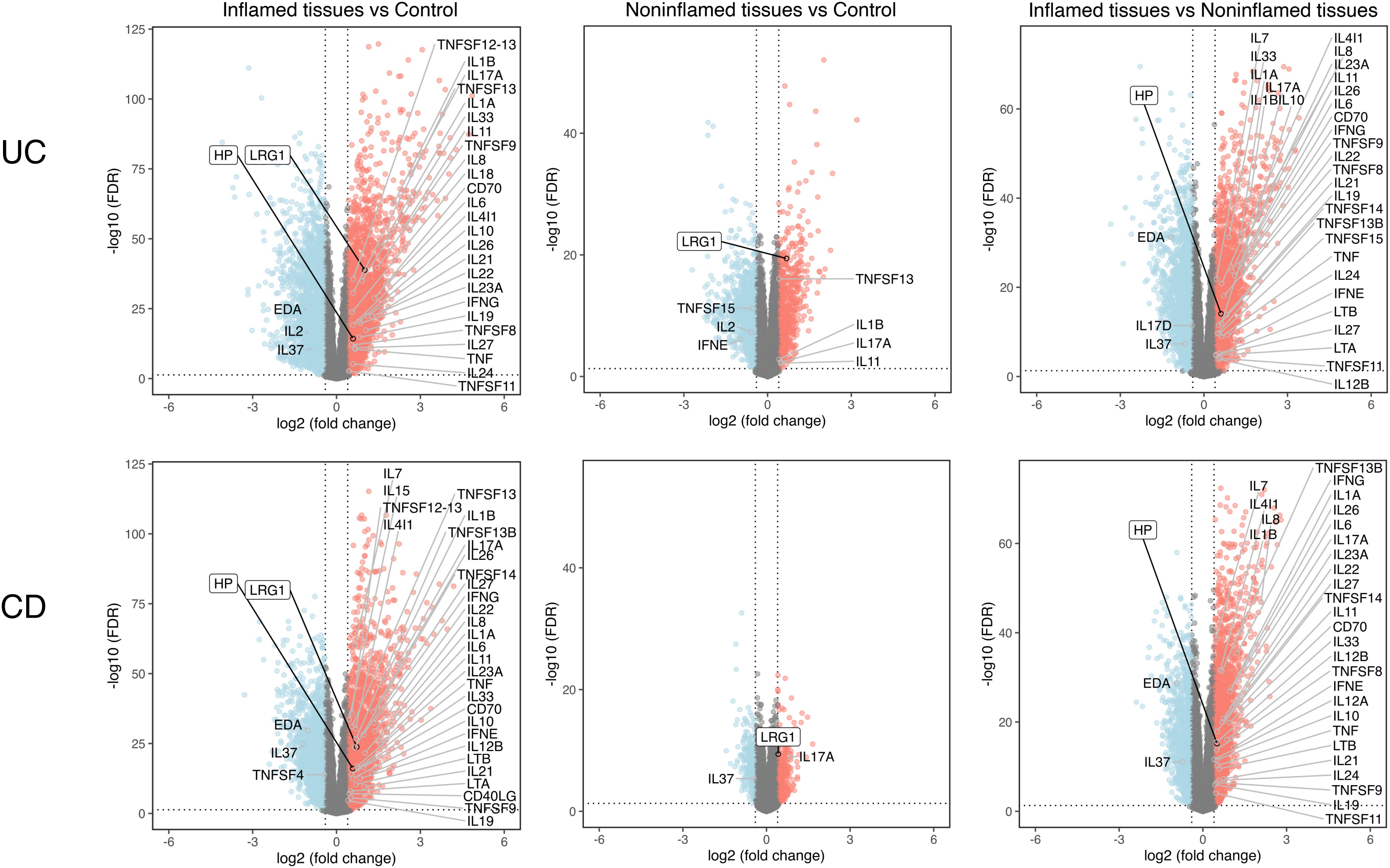
Differential mucosal expression of HP and LRG1 in public transcriptomic datasets. Differential expression analyses of *HP* and *LRG1* in inflamed and non-inflamed intestinal mucosa from patients with UC and CD compared with healthy controls using public bulk transcriptomic datasets.

**Supplementary Figure 9.**
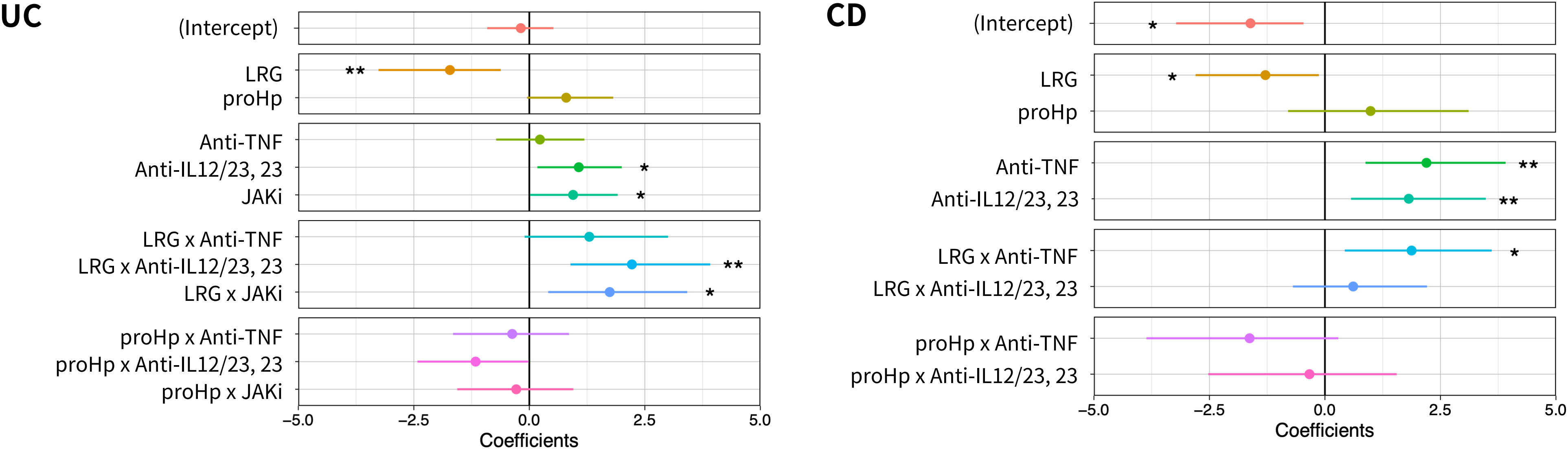
Standardized regression coefficients for biomarkers, treatment classes, and interaction terms. Forest plots showing standardized regression coefficients from the final logistic regression models for UC and CD, including biomarker effects, treatment-class effects, and biomarker–treatment interaction terms. Statistical significance is indicated as follows: *P < 0.05; **P < 0.01.

**Supplementary Figure 10.**
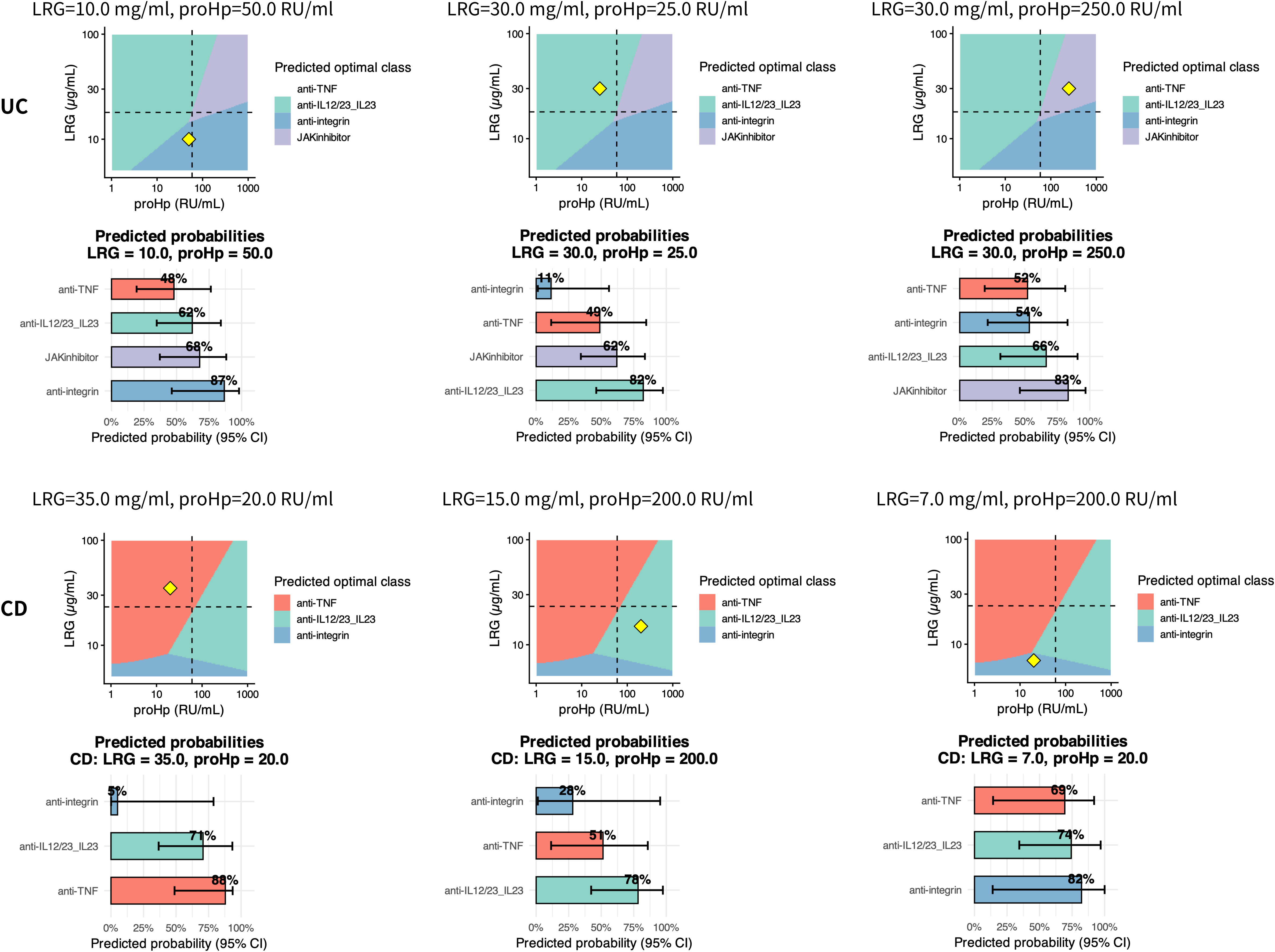
Predicted treatment success probabilities at representative biomarker coordinates. Predicted probabilities of treatment success with 95% confidence intervals for each therapeutic class at representative coordinates within the LRG–proHp biomarker space in UC and CD.

**Supplementary Figure 11.**
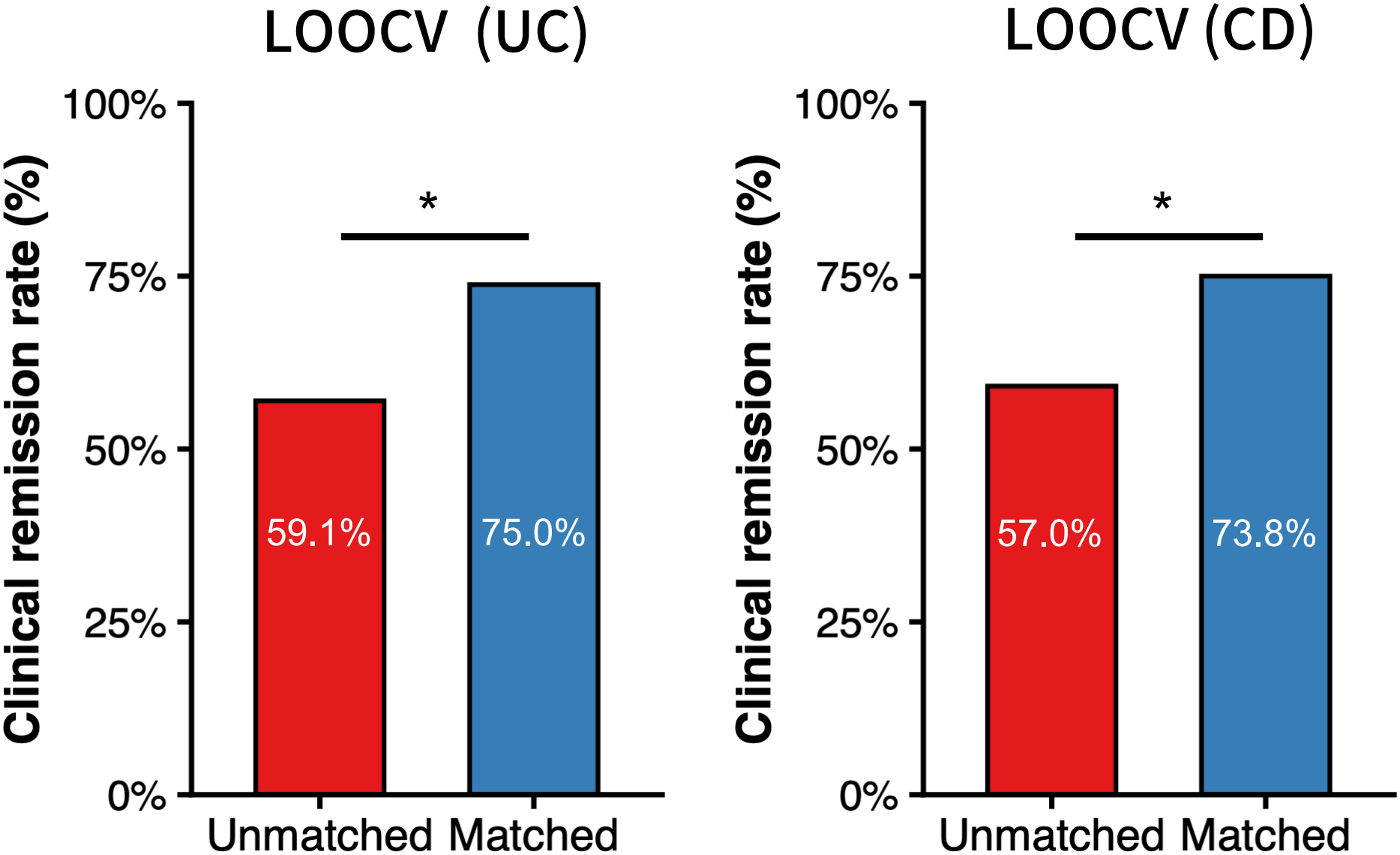
Leave-one-out cross-validation analyses of the dual-biomarker treatment model. Clinical remission rates in model-matched and unmatched patients were evaluated using leave-one-out cross-validation in UC and CD.

