## Supplementary figures and images for "A Dual-Axis Biomarker Framework Using Serum Leucine-rich Alpha-2 Glycoprotein and Prohaptoglobin for Treatment Stratification in Inflammatory Bowel Disease"

### Supplementary Tables

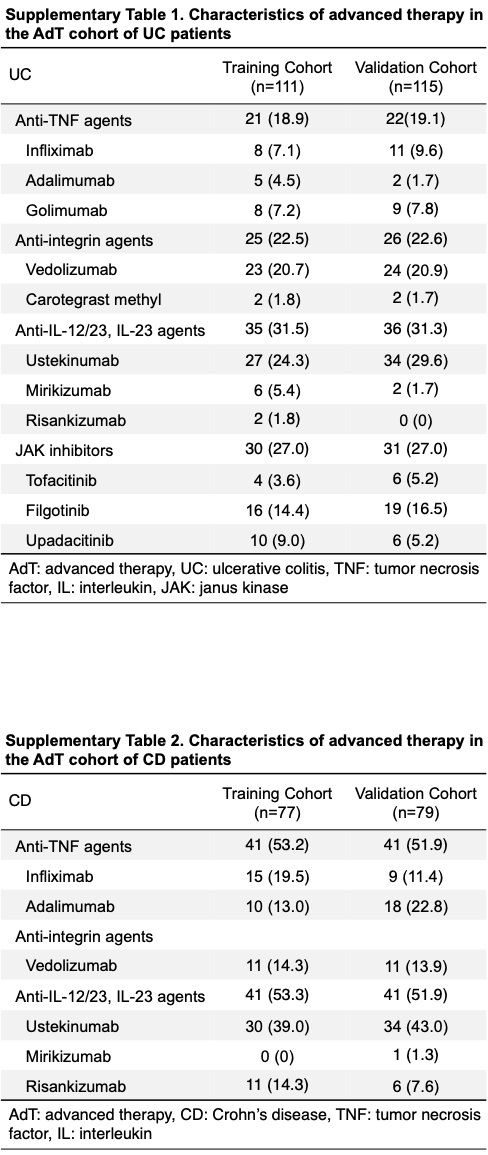

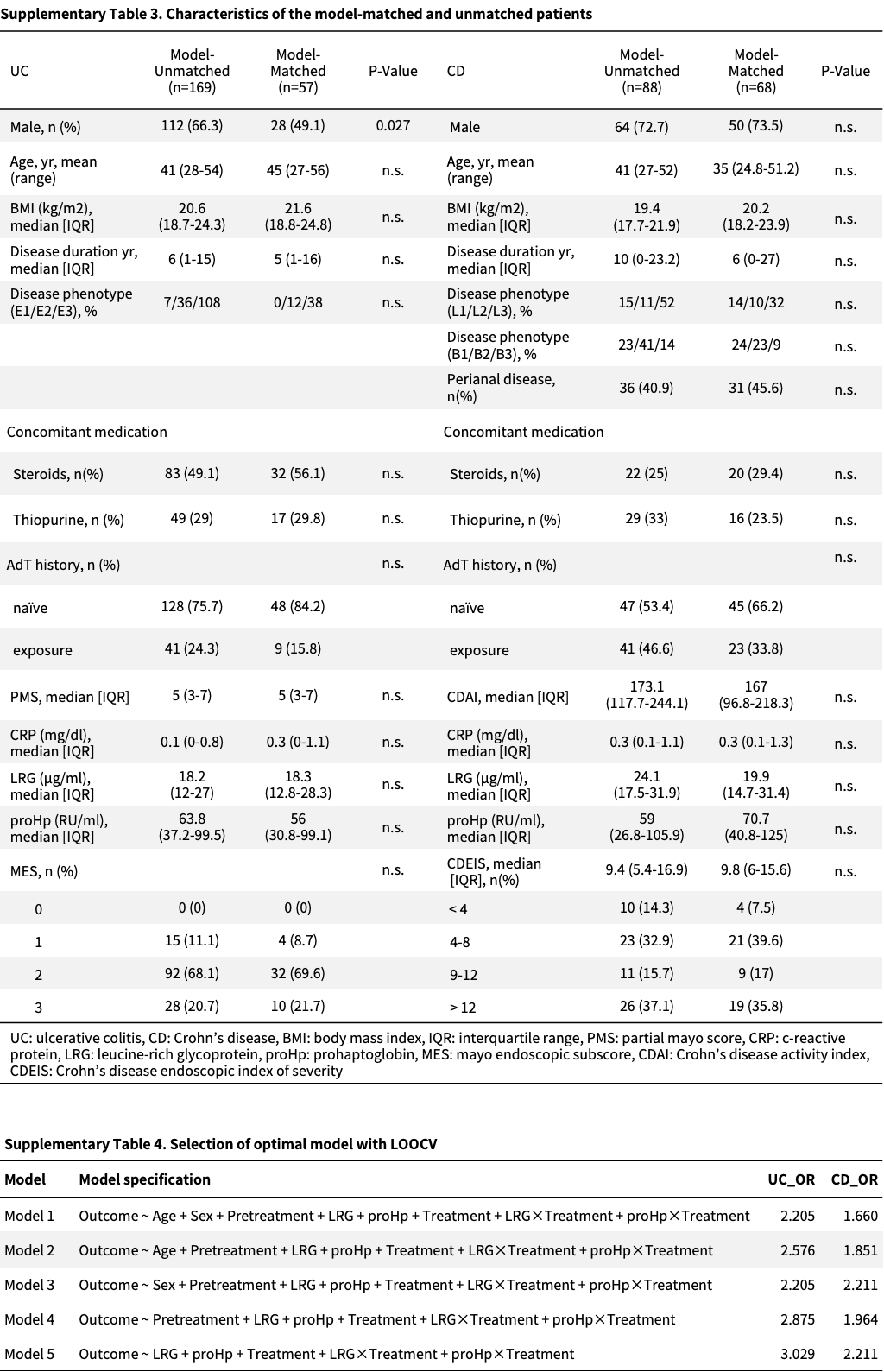

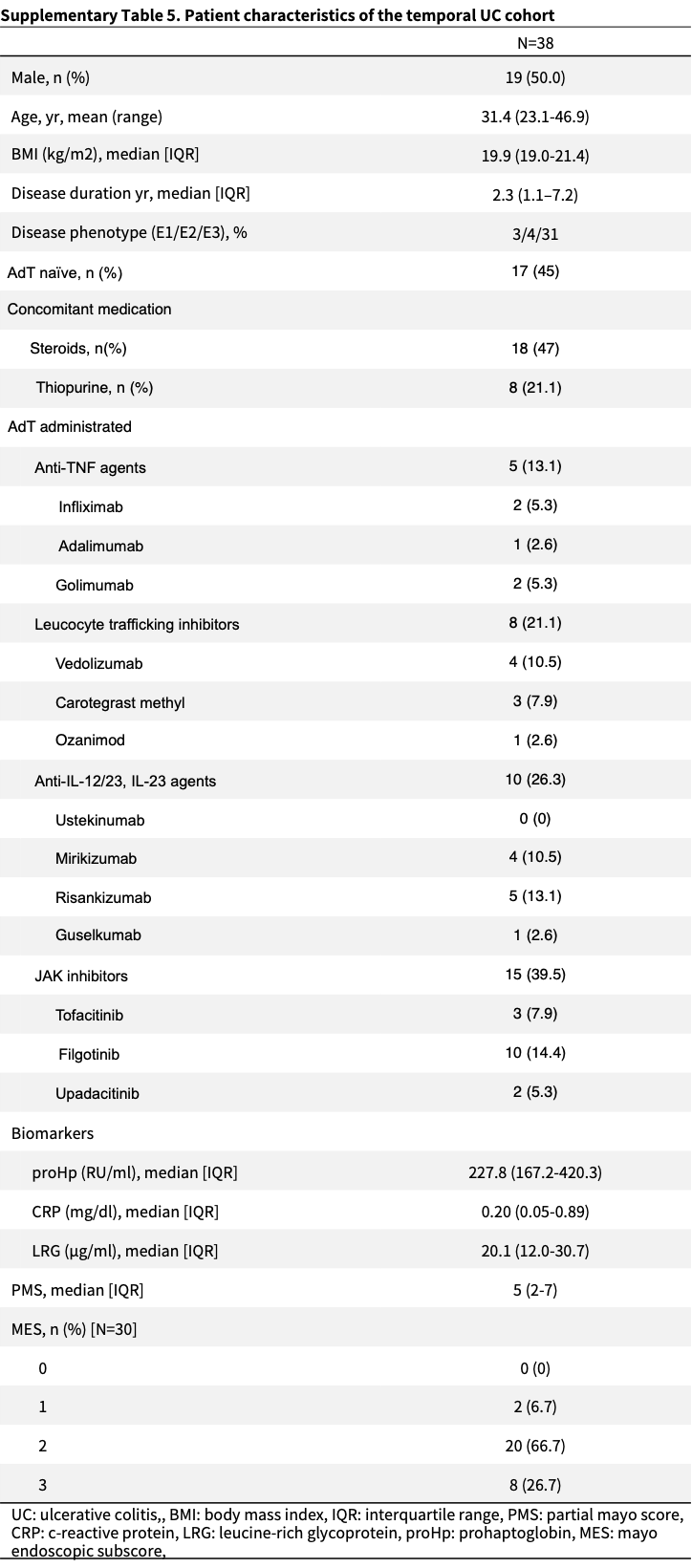

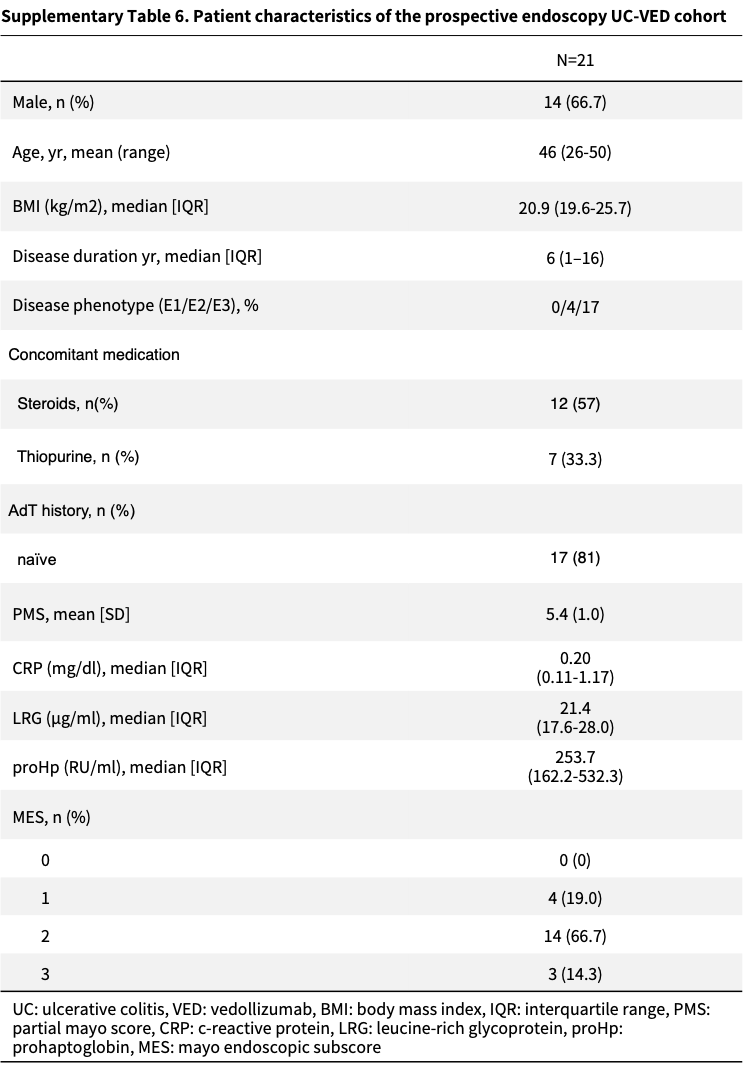

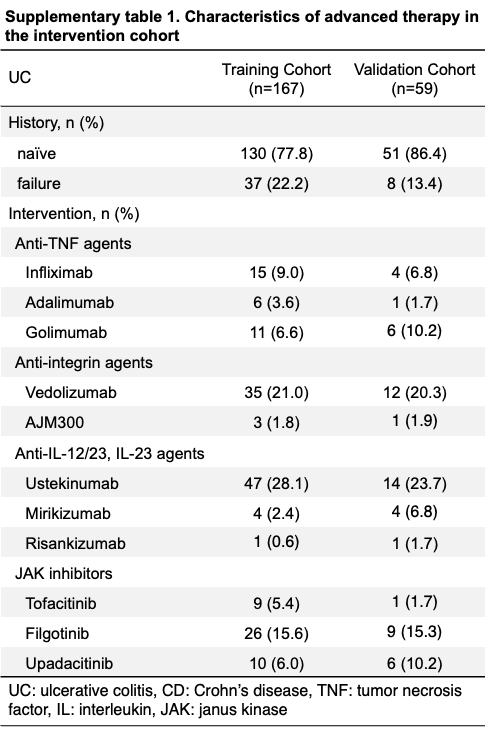

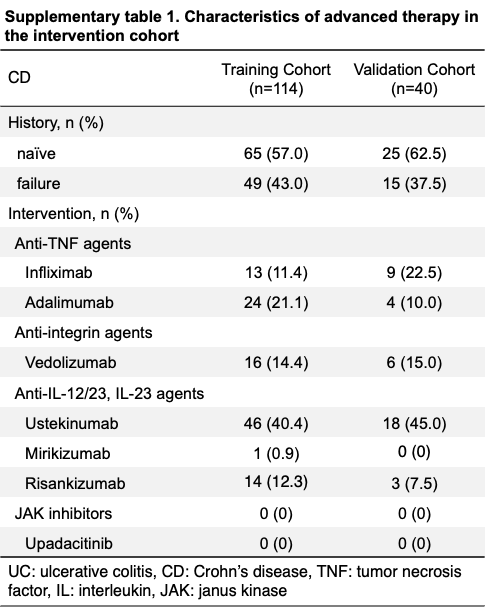
