## Supplementary methods for "A Dual-Axis Biomarker Framework Using Serum Leucine-rich Alpha-2 Glycoprotein and Prohaptoglobin for Treatment Stratification in Inflammatory Bowel Disease"

**Study Size and Missing Data**

No formal sample-size calculation was performed. All eligible patients meeting the criteria for the respective analytic cohorts during the predefined study periods were included. Eligibility for each analysis generally required availability of the measurements necessary for that analysis. Accordingly, patients with missing biomarker, endoscopic, cytokine, or treatment-outcome data required for a specific analysis were excluded from that analysis, unless otherwise specified. Missing baseline characteristics were retained as missing and were not imputed. In the prospective vedolizumab cohort, patients with missing post-induction MES were classified as not having achieved mucosal healing, as specified above. Values below the assay detection limit were handled separately as described in the Cytokine Profiling and Preprocessing section.

**Endoscopic Severity Analysis and ROC Evaluation**

Associations between serum biomarkers and endoscopic disease activity were evaluated in patients who underwent serum biomarker measurement and endoscopic assessment within a two-month interval. Endoscopic severity was assessed using the Mayo Endoscopic Subscore (MES) for ulcerative colitis (UC) and the Crohn’s Disease Endoscopic Index of Severity (CDEIS) for Crohn’s disease (CD). Mucosal healing (MH) was defined as MES ≤1 in UC and CDEIS <4 in CD.

Receiver operating characteristic (ROC) analyses were performed to evaluate the ability of individual biomarkers (CRP, LRG, and proHp) and biomarker combinations to discriminate predefined endoscopic activity thresholds. For combination models, multivariable logistic regression models were constructed using the corresponding biomarkers, and predicted probabilities were used to generate ROC curves. Areas under the curve (AUCs) were compared using DeLong’s method for correlated ROC curves.

**Biomarker Principal Component Analysis**

To characterize relationships among serum biomarkers, principal component analysis (PCA) was performed using CRP, LRG, and proHp. Biomarker values were log10-transformed when appropriate, centered, and scaled prior to PCA. Principal components were calculated using the prcomp function in R. Loading vectors and sample scores were visualized using PCA biplots to examine the relative contribution and orthogonality of individual biomarkers.

**Cytokine Profiling and Preprocessing**

Serum cytokines were measured using a Cytometric Bead Array (CBA; BD Biosciences). The panel included IL-1β, IL-5, IL-6, IL-8, IL-10, IL-12/23p40, IL-17A, MCP-1, and TNF. IL-4, IL-13, IFN-γ, and IL-22 were excluded from downstream analyses because more than 90% of measurements were below the lower limit of detection.

Values below the detection limit were imputed as one-half of the lower detection threshold. Cytokine concentrations were subsequently log10-transformed prior to statistical analyses.

**Cytokine Principal Component Analysis and Clustering**

Principal component analysis was performed on centered and scaled cytokine concentrations. The first two principal components (PC1 and PC2) were retained for downstream analyses. Cytokine loading vectors were examined to identify major inflammatory axes, and PC scores were used to represent individual cytokine profiles in reduced-dimensional space.

Associations between cytokine-derived principal components and endoscopic disease severity were assessed using Spearman rank correlation coefficients and Jonckheere–Terpstra trend tests.

For clustering analyses, cytokine concentrations were standardized using z-score normalization. Hierarchical clustering was performed using Euclidean distance and Ward.D2 linkage. Heatmaps were generated using the ComplexHeatmap package to visualize cytokine modules and severity-associated clustering patterns.

**Principal Component Regression**

To quantify the extent to which serum biomarkers reflected cytokine-derived inflammatory axes, principal component regression analyses were performed. Individual biomarkers (CRP, LRG, and proHp) were modeled as dependent variables, whereas PC1 and PC2 scores were included as explanatory variables. All variables were standardized before analysis.

Standardized regression coefficients were calculated to facilitate direct comparison of effect sizes. Statistical significance was evaluated using two-sided t-tests, and false discovery rate correction was performed using the Benjamini–Hochberg procedure.

**Generalized Additive Models for Cytokine Gradient Mapping**

To visualize cytokine distributions across the dual-biomarker space, generalized additive models (GAMs) were fitted separately for each cytokine. Cytokine concentrations were modeled as smooth functions of log-transformed LRG and proHp values using a bivariate thin-plate regression spline implemented in the mgcv package.

Models were specified using the form:

cytokine ~ s(proHp_log, LRG_log, k = 20)

Smoothing parameters were estimated using restricted maximum likelihood (REML). Predicted cytokine concentrations were calculated over a high-resolution grid spanning the observed biomarker ranges and visualized as two-dimensional gradient maps.

**Public Transcriptomic Analysis**

Public bulk transcriptomic datasets (GSE193677) were analyzed to investigate differential expression of HP and LRG1 in intestinal inflammation.

**Public single-cell RNA-sequencing data (GSE231993) were additionally analyzed to investigate the inflammatory microenvironment associated with epithelial HP expression. Epithelial HP-positive and HP-negative samples were compared using expression-burden analyses for cytokine- and chemokine-related genes, including IL22, CXCL8, CCL2, IL17A, IFNG, TNF, IL10, and IL23A.**

Raw count matrices were processed using edgeR and limma. Genes with a false discovery rate (FDR) <0.05 and an absolute log2 fold-change >0.4 were considered differentially expressed. Principal component analyses, Kruskal–Wallis tests, and Jonckheere–Terpstra trend tests were used to assess associations with disease activity and endoscopic severity.

**Murine Colitis Experiments**

Dextran sodium sulfate (DSS) colitis was induced in 7–10-week-old C57BL/6 mice by administration of 1.5–2.0% DSS in drinking water for 5–7 days. Intestinal epithelial cells were isolated using EDTA-based dissociation, whereas lamina propria mononuclear cells were obtained through enzymatic digestion. Splenic CD11b-positive myeloid cells were isolated by flow cytometric sorting. Hp gene expression was quantified using quantitative PCR or analyzed using publicly available RNA sequencing datasets. All experiments and procedures were approved by the Ethical Committee of the Animal Experiment Facility, School of Medicine, Division of Health Sciences, the University of Osaka (R05-3-02).

**Cell Culture and Cytokine Stimulation Experiments**

Caco-2 epithelial cells and THP-1 monocytic cells were cultured under standard conditions. Cells were stimulated with IL-22, IL-6, IL-1β, or TNF-α to evaluate induction of HP expression and proHp production.

To investigate STAT3 dependency, cells were pretreated with the STAT3 inhibitors Stattic or C188-9 before cytokine stimulation. Human colonic organoids were similarly stimulated with IL-22. Conditioned media were analyzed using ELISA and Western blotting.

**In Situ Hybridization**

Localization of HP transcripts was evaluated using the RNAscope 2.5 HD Assay-Brown system (Advanced Cell Diagnostics). Tissue sections were hybridized with an HP-specific probe (Hs-HP-C1) according to the manufacturer’s instructions. Signal amplification was performed using the standard six-step amplification protocol. Hybridization signals were visualized using DAB and counterstained with Mayer’s hematoxylin.

**Treatment-Response Model Construction**

Candidate treatment-response models were constructed using CRP, LRG, proHp, and their combinations. Specifically, six biomarker configurations were evaluated: CRP alone, LRG alone, proHp alone, CRP+LRG, CRP+proHp, and LRG+proHp.

Baseline biomarker values were log-transformed when appropriate and subsequently standardized. Logistic regression models included therapeutic class and predefined biomarker-by-treatment interaction terms. Therapeutic classes included anti-TNF agents, anti–IL-12/23 or IL-23 therapies, anti-integrin therapies, and JAK inhibitors.

Predicted remission probabilities were calculated for each therapeutic class across a high-resolution LRG–proHp coordinate space. At each coordinate, the treatment class associated with the highest predicted remission probability was defined as the model-recommended therapy. The treatment-selection model was developed and evaluated retrospectively and was not used to guide therapeutic decision-making.

**Repeated Random-Split Validation**

To assess model stability, repeated random train–validation resampling was performed using 30 independent random train–validation splits. In each iteration, patients were randomly divided into disease-stratified training and validation cohorts at a 1:1 ratio. Models were fitted exclusively in the training cohort and evaluated in the corresponding validation cohort.

Patients were classified as matched or unmatched according to concordance between administered therapy and model-recommended treatment. Remission rates, remission-rate differences, odds ratios, and associated P values were calculated for each iteration.

**Cross-Validation Procedures**

Model robustness was further assessed using leave-one-out cross-validation (LOOCV) and 5-fold cross-validation.

For LOOCV, one patient was withheld at each iteration, the model was fitted using the remaining patients, and treatment recommendations were generated for the withheld individual. This process was repeated until predictions had been obtained for all patients.

For 5-fold cross-validation, the dataset was randomly partitioned into five approximately equal subsets. Models were fitted using four folds and evaluated in the remaining fold. This process was repeated until all folds had served as the validation set once.

Matched/unmatched classifications generated from cross-validated predictions were used to calculate remission rates and odds ratios.

**Temporal Validation**

The prespecified treatment-selection model developed in the original training cohort was applied without model updating to a temporally independent UC cohort enrolled during a later study period. For each patient, the predicted probability of clinical remission for the administered therapeutic class was calculated. Associations between predicted probabilities and clinical remission were evaluated using Wilcoxon rank-sum tests, logistic regression analyses, and receiver operating characteristic analyses.

**Independent Evaluation in Vedolizumab-Treated Patients**

The final treatment-selection model was evaluated in an independent prospective cohort of UC patients treated with vedolizumab. MH was assessed at Week 14. Mucosal healing was defined as improvement to MES ≤1 in patients with a baseline MES of 2–3, and to MES 0 in patients with a baseline MES of 1.

Patients were classified as matched or unmatched according to whether vedolizumab was the model-prioritized treatment. Mucosal healing rates were compared between matched and unmatched groups. ROC analyses were performed to evaluate the ability of model-predicted probabilities to identify mucosal healing. Predicted probabilities were additionally compared between mucosal-healing and non-healing groups using Wilcoxon rank-sum tests.

**Software and Statistical Analysis**

All analyses were performed using R version 4.4.2. Principal component analyses were performed using prcomp, ROC analyses using pROC, generalized additive models using mgcv, and heatmap visualizations using ComplexHeatmap.

Pairwise comparisons of model performance obtained from identical train–validation splits were performed using paired Wilcoxon signed-rank tests. Correlation differences between dependent performance metrics were additionally evaluated using Steiger’s test where appropriate.

All statistical tests were two-sided. P values <0.05 were considered statistically significant unless otherwise specified.

**Patient and Public Involvement**

Patients and the public were not involved in the design, conduct, reporting, or dissemination plans of this research.
